# Extracting what patients need from portal messages across cardiovascular-kidney-metabolic stages

**DOI:** 10.64898/2026.12.28.26371356

**Authors:** Matthias C. Lutz, Jimin Hwang, Sulaiman Somani, Summer Ngo, Eleni Linos, Daniel S. Kim, Alexander T. Sandhu, David J. Maron, Euan Ashley, Bjoern M. Eskofier, Fatima Rodriguez, Paul Schmiedmayer

## Abstract

Patient portal messages connect patients with their care teams between visits for help with prevention and chronic disease care. Understanding the needs patients express in their own words can guide the design of patient-facing AI tools. To identify these needs at scale, we developed HEARD, a physician-validated large language model pipeline that reconstructs conversations, extracts individual needs and groups similar ones into themes. Our ANCHOR algorithm applies the 2026 cardiovascular-kidney-metabolic (CKM) guideline to link each need to the patient’s stage in the year of writing, from stage 0 (no CKM risk factors) to stage 4 (established cardiovascular disease). Across 55 million Stanford Health Care messages (2009–2026), we identified 19,591,683 needs from 603,327 patients. Of these, 12,335,676 fell into 115 clusters. Five of the ten largest concerned organizing care. Each stage had a distinct, reproducible mix of themes. Clustered needs per patient-year nearly doubled between stages 0 and 4.

## 1 Introduction

People with chronic disease spend only a few hours a year with a clinician and are on their own for the roughly 5,000 hours they are awake in between [1]. During that time, their questions about a new symptom, a test result or a prescription that is running out typically reach the care team through a patient portal, where they can write at any hour. As a result, message volume has risen steeply [2, 3], and the immediate release of test results adds to it [4–6], as patients often see a result before their clinician does and ask about it [6].

These messages record every question, implicit concern or request that a patient brings to the care team in expectation of help, in the patient’s own words and at the moment it arises. Each of these is what we call a need in this study. Messages hold whatever a patient chooses to raise, whereas questionnaires, interviews and clinical notes record only what is elicited in a setting and within a frame chosen by a clinician or researcher. They give the patient’s unfiltered perspective on what is needed between visits, a source of information that has been missing at scale.

Earlier work recognized portal messages as a record of patient needs, training classifiers on a small sample of 1,000 hand-labeled messages to recognize four types of needs [7]. Later supervised classifiers also sorted messages into predetermined categories and by design could find nothing outside them [8–10], a constraint that unsupervised topic modeling removed. One study assigned each message of one cancer center to its most salient topic to trace the growth in message volume, although one message can carry several needs [11], and another derived the five most frequent clinical concerns of patients with breast or skin cancer, excluding administrative topics, to generate research questions [12].

Such knowledge of what patients need matters especially where disease is chronic, common and managed largely at home, as in cardiovascular disease (CVD), which accounted for 915,973 deaths in the United States in 2023 [13], with heart disease remaining the leading cause of death [14]. It often occurs together with kidney and metabolic disease, with 26.3% of US adults carrying at least one cardiac, renal or metabolic condition [15] and an estimated 40% of people with diabetes developing chronic kidney disease (CKD) during their lifetime [16]. To capture how they drive one another, the American Heart Association (AHA) defined the cardiovascular-kidney-metabolic (CKM) syndrome in 2023 as one spectrum, staged from no CKM risk factors at stage 0 to established CVD at stage 4 [17]. A multisociety guideline refined the staging criteria in 2026, tying prevention and management to each stage and calling for less fragmented care across specialties [18], especially as almost 90% of US adults met the 2023 criteria for stage 1 or higher [19]. The stages thus provide one clinical scale for nearly the whole adult population, which makes it possible to compare what adults need along the whole course of a chronic disease under a single guideline. Where this staging has been applied retrospectively to routine data, however, stages were sometimes collapsed [20, 21], and they have not yet been related to what patients ask.

A systematic understanding of these patients’ needs across this continuum has become increasingly important, as the load of answering messages on care teams [3, 22] has led to language models drafting replies for clinicians to review, inside the electronic health record [23] and in simulation studies [24, 25]. Yet to our knowledge no study has used a dedicated pipeline to extract each individual need at the scale of an entire health system and relate it to a clinical axis.

We therefore developed and audited HEARD (Health-need Extraction And Retrieval from Dialogue), a pipeline that uses an on-premise language model to extract from portal messages each need a patient raised and to group these needs into recurring themes (Fig. 1). We demonstrated its use on 55 million messages exchanged over seventeen years by patients spanning all five CKM stages. To show how those needs change along a clinical axis, we also developed ANCHOR (ANnually-anchored CHronological Ordering of Risk), our algorithmic implementation of the 2026 CKM guideline, which assigns each patient an annual clinical stage from the structured record and relates each need to the stage in the year it was written. We then mapped what these patients need across the disease spectrum and examined whether the mix of needs differed between CKM stages. This mapping of needs can inform the development and evaluation of digital tools and artificial intelligence (AI) models built to support these patients.

**Figure 1:**
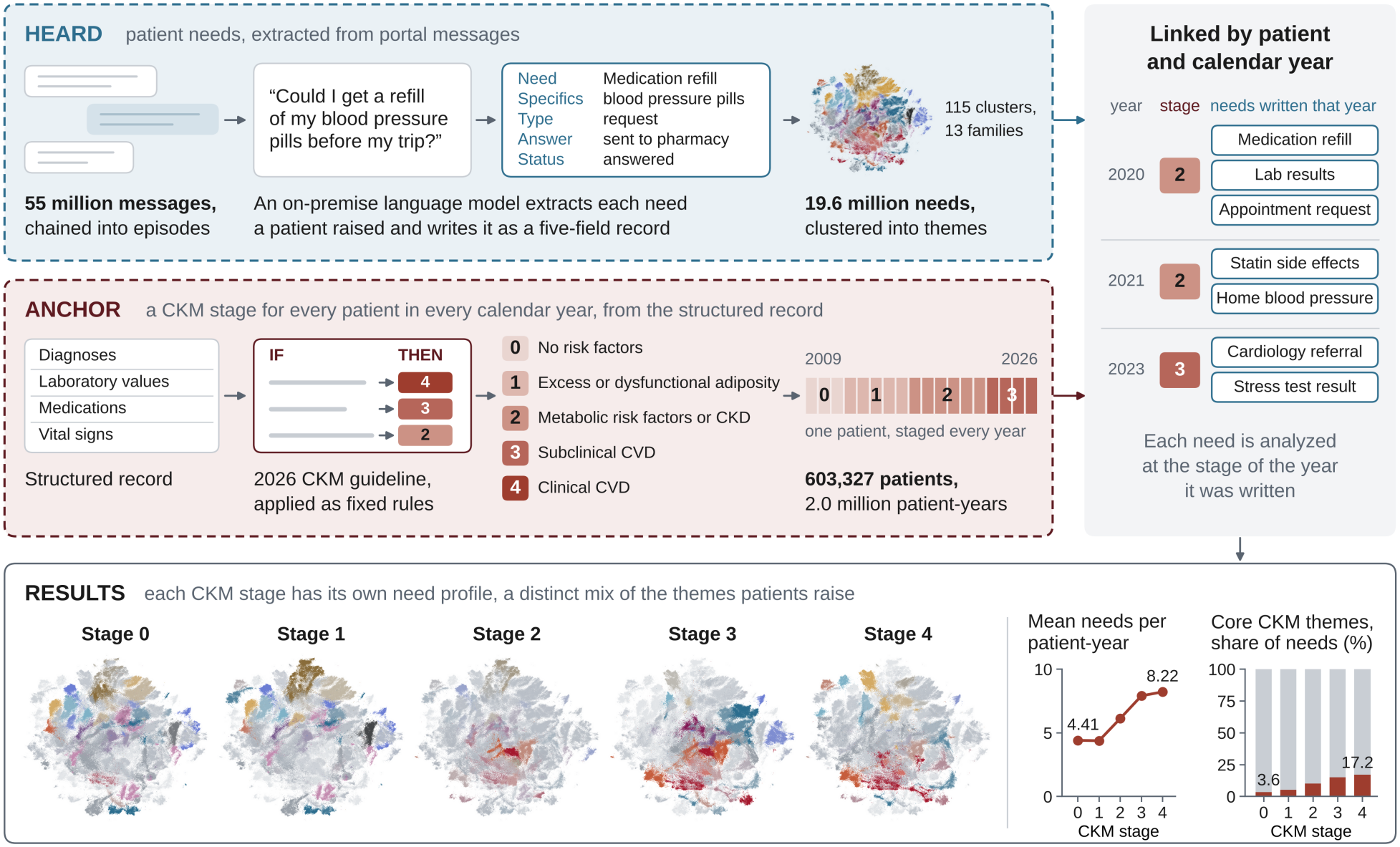
Study overview. HEARD (blue dashed frame) extracts patient needs from portal messages: messages are chained into episodes, and an open-weight language model run on premise first lists every need in an episode and then writes each as a five-field record. The needs are then clustered into themes. ANCHOR (dark red dashed frame) applies the 2026 CKM guideline as deterministic rules to the structured record and assigns every patient a stage for every calendar year from 2009 to 2026, which yields a longitudinal record of stages for each patient. Each need is thereby analyzed at the patient’s stage of the year in which it was written. The lower part previews the results, with the need profile of each stage (Fig. 3), the mean clustered needs per patient-year at each stage, and the share of the 12 core CKM themes (dark) among all clustered needs (gray) at each stage (Fig. 4). The example message, its record and the example patient are invented for illustration. HEARD, Health-need Extraction And Retrieval from Dialogue; ANCHOR, ANnually-anchored CHronological Ordering of Risk; CKM, cardiovascular-kidney-metabolic; CKD, chronic kidney disease; CVD, cardiovascular disease.

## 2 Results

### 2.1 Extracting patient needs at scale

HEARD reconstructed conversations from 55,255,738 portal messages and extracted 19,591,683 needs from the messages of 603,327 staged patients (Fig. 1). These patients contribute 2,035,092 staged patient-years with at least one need. Full cohort characteristics are given in Supplementary Note 1. Of the 19,591,683 needs, 12,335,676 from 569,252 patients fall into 115 recurring clusters, and we refer to these as clustered needs (Fig. 2; §4.4). Each cluster represents one theme of needs, and the clusters are grouped into 13 overarching families. The remaining 37.0% of needs lie in no region dense enough to form a cluster at this resolution and are carried as their own group throughout.

**Figure 2:**
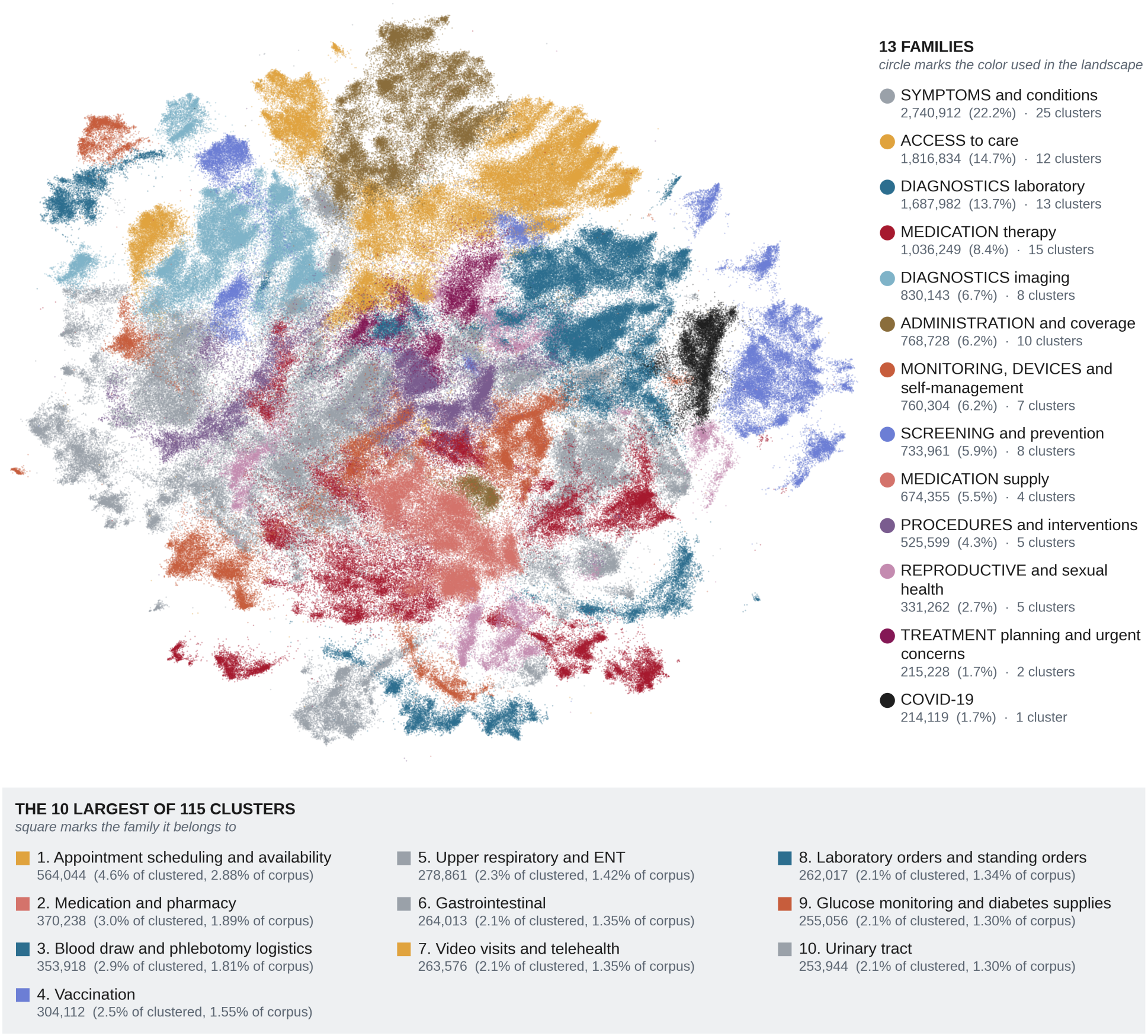
The semantic landscape of patient needs. The 115 clusters, holding 12,335,676 of the 19,591,683 extracted needs, in a two-dimensional projection colored by their 13 overarching families. Points are a random sample of 600,000 of the 11,029,138 distinct clustered needs. Family shares are of clustered needs; the ten largest clusters are also given as shares of all extracted needs (corpus). The projection is for display only; clusters and families come from the ten-dimensional analysis space (§4.4). CKM, cardiovascular-kidney-metabolic; ENT, ear, nose and throat.

Two physicians independently audited 301 extracted needs in 163 episodes, blinded to each other and to the patient’s stage (§4.3; Supplementary Note 2). Weighted back to the corpus, they judged that 97.2% and 95.8% of needs reproduced what the patient asked and that 97.3% and 92.8% of episodes contained no missed need, and the results for all criteria are given in Supplementary Table 3.

Across five repetitions of the clustering with varied random seed, agreement with the reference partition, measured by the Adjusted Rand Index, was 0.914 (0.891 to 0.949) over the distinct needs both runs of a pair assign to a cluster and 0.706 (0.687 to 0.734) over all distinct needs including the unclustered. The themes themselves were largely stable, and across the five runs 88.9 to 90.6% of distinct needs were either clustered in both the run and the reference or unclustered in both. The twenty largest clusters overlap at a Jaccard index of 0.816.

### 2.2 The needs of CKM patients

Among the 13 families, symptoms and conditions form the largest with 22.2% of clustered needs, followed by access to care with 14.7%, laboratory diagnostics with 13.7% and medication therapy with 8.4% (Fig. 2). The three operational families, access to care, administration and coverage, and medication supply, together hold 26.4%. Of the 115 clusters, 61 are clinically defined, meaning that their needs concern the same clinical topic, and 54 are function-defined, meaning that their needs are the same type of request independent of the clinical topic, such as scheduling, refills, forms or the release of a result. The two kinds hold 52.4% and 47.6% of clustered needs.

Of the ten largest clusters, five are about organizing care and not about a condition, namely appointment scheduling, medication and pharmacy, blood draws, video visits and laboratory orders. Three are symptom themes, namely upper respiratory, gastrointestinal and urinary tract, and the remaining two are vaccination and glucose monitoring. The largest, appointment scheduling, holds 4.6% of clustered needs. Counted in occurrences, the ten largest clusters hold 25.7% of clustered needs and the smallest 57 together hold 25.0%.

The 12 core CKM themes, each about a condition of the CKM definition or its drugs, measurements or examinations (§4.4; Supplementary Table 5), hold 11.1% of the 12,335,676 clustered needs and are spread across five of the 13 families, and six of them are function-defined. Across all 19,591,683 needs, including those in no cluster, core CKM needs make up 9.9% (95% confidence interval (CI) 9.1 to 11.1).

### 2.3 Each CKM stage has its own need profile

Within that broad mix of needs, which reflects the breadth of the AHA definition itself, we found that each CKM stage nonetheless has its own stage-specific need profile, a reproducible mix of needs in which each theme holds its own share (Fig. 3).

**Figure 3:**
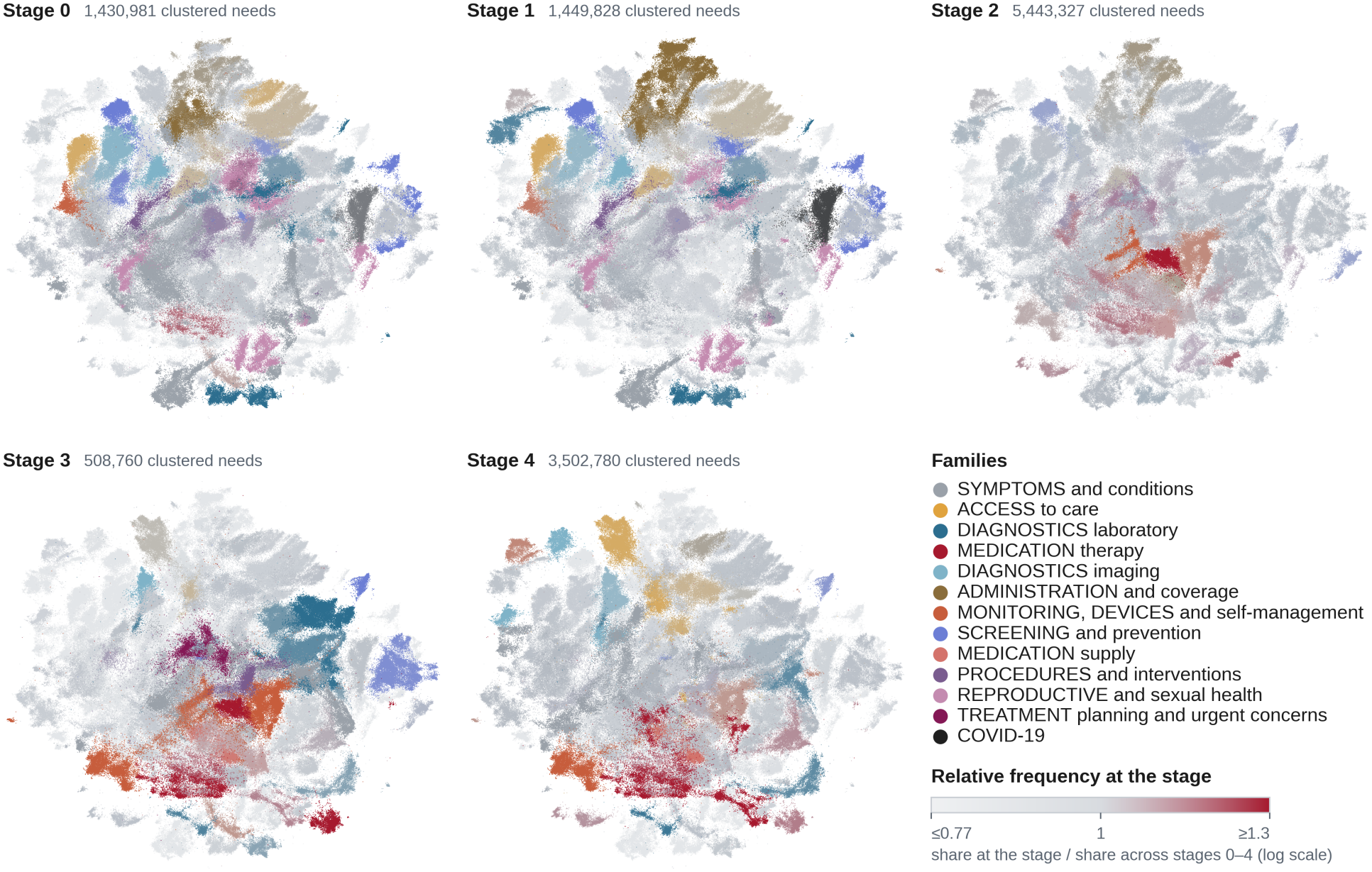
The need profile of each CKM stage. Every panel shows the same 600,000 need texts as Fig. 2, in the colors of the 13 families. The strength of color gives how frequent a theme is at that stage compared with all stages together, as the theme’s share of the stage’s clustered needs divided by its share of all 12,335,676 clustered needs, on a logarithmic scale. A theme as frequent as across all stages is gray, a theme at least 1.3 times as frequent carries its full family color, and a theme at 0.77 times or less is light gray. CKM, cardiovascular-kidney-metabolic.

Across the stages, the need profile shifts toward the themes of more advanced disease, as cardiometabolic needs gain share, reproductive needs lose it, and the number of needs per patient-year rises. The five largest gains between stage 0 and stage 4 are all cardiometabolic themes, namely cardiac symptoms and cardiology referral (+2.09 percentage points), blood-pressure monitoring (+2.04), glucose monitoring and diabetes supplies (+1.63), anticoagulation (+1.40) and echocardiography (+1.33) (Fig. 4). Relative to their share at stage 0, three drug themes grow most, antihypertensives from 0.03 to 1.35% of the stage’s needs, glucagon-like peptide-1 (GLP-1) receptor agonists from 0.05 to 0.79% and anticoagulation from 0.14 to 1.54%. Blood-pressure monitoring, for example, ranks 107th among all themes at stage 0 and 8th at stage 4, rising from 0.22 to 2.26% of that stage’s needs. Together, the eleven themes that gain more than half a percentage point between the endpoints grow from 5.3 to 18.7%, and all but the theme “video visits” are core CKM themes.

**Figure 4:**
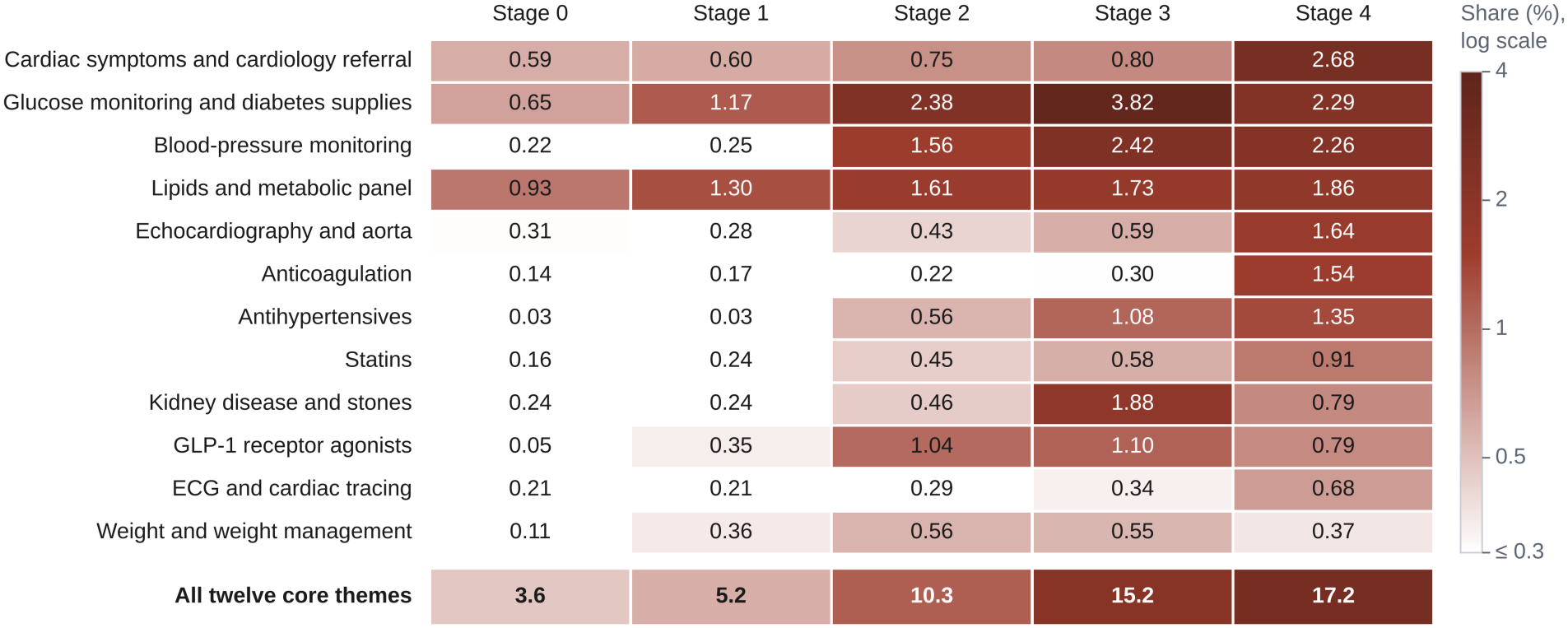
Heatmap of the 12 core CKM themes across stages. Share of each stage’s clustered needs (%) for the 12 core CKM themes, ordered by their share at stage 4. Each need is counted at the patient’s CKM stage in the year it was written. Shading of the 12 themes shows the share on a logarithmic scale (white at 0.3% or less). The bottom row gives the 12 themes together and is shaded on a separate linear scale. CKM, cardiovascular-kidney-metabolic; ECG, electrocardiogram; GLP-1, glucagon-like peptide-1.

The eleven themes that lose more than half a percentage point contract from 16.5 to 6.9% and are led by reproductive and female-specific themes, with fertility (*−*1.71 percentage points), contraception (*−*1.20), mammography (*−*0.88) and menopause (*−*0.81) among the five largest falls, alongside thyroid (*−*0.88). Part of that loss goes with the older and more often male population of the later stages, but among women of the same age these themes still lose share, as other needs grow around them and as contraception, mammography and menopause are themselves raised less often (Supplementary Table 8).

Of the 114 themes, the two lexically separated GLP-1 clusters counted as one (§4.4), 67 change materially between stage 0 and stage 4, moving by more than half a percentage point in share or by a factor of more than 1.25; for comparison, the median theme holds 0.640% of clustered needs. Counted per need, 19.7 percentage points of needs sit in a different theme at stage 4 than at stage 0, and the Spearman rank correlation between the two profiles is only 0.481. Counted per patient-year, the shift is 21.7 percentage points.

The share of the 12 core CKM themes rises accordingly with every stage, from 3.6% of clustered needs at stage 0 to 17.2% at stage 4 (Fig. 4), but still remains a minority at every stage even when every theme that could possibly concern CKM is counted as well (Supplementary Table 5).

The differences between stages are far larger than the noise in the measurement. When the patients are split at random into two halves and each stage’s profile is computed separately in each half, the two versions of the same stage lie a median 1.08 percentage points apart per patient-year and their rank correlation is 0.987 to 0.999, whereas two different stages lie a median 12.6 percentage points apart, about twelve times as far. Standardizing for age and sex narrows the 19.7 percentage points between stage 0 and stage 4 to 16.4, and the profiles remain apart when standardized for the frequency of clinical contact or for calendar years and among patients whose clustered needs fall in two or more stages (Supplementary Table 6).

Volume rises alongside composition, from 4.41 clustered needs per patient-year at stage 0 to 8.22 at stage 4 (Fig. 1), a 1.86-fold difference that widens to 1.97-fold at a common age and sex mix (Supplementary Table 6), and patients at stage 4 are seen about 2.4 times as often (Supplementary Table 7). Stages 0 and 1 lie within one percent of each other, and the rise is concentrated between stages 1 and 3, which carry 3.52 of the total increase of 3.81. Logistical needs grow almost in step with the total, as five logistical themes, appointment scheduling and availability, medication and pharmacy, pharmacy routing, phone contact and messaging, and test results and their release, hold a nearly constant share, 11.56% at stage 0 and 10.94% at stage 4, and their number per patient-year rises from 0.51 to 0.90, 1.76-fold against 1.86-fold for all clustered needs.

## 3 Discussion

What patients need from their care team has been hard to observe directly, since interviews and surveys often reach small numbers and carry recall and framing effects, and clinical notes record what a clinician wrote down, not what a patient raised in their own words. This study shows that large language models can extract these needs effectively from patient portal messages at large scale. With our HEARD pipeline, we extracted needs from 55 million messages, and two physicians who audited a sample judged that the extraction reproduced what patients had asked. With ANCHOR, our algorithmic implementation of the 2026 guideline staging [18], we linked each need to the patient’s CKM stage at the time of writing, and the needs followed the clinical progression across the stages, with cardiometabolic themes gaining share at each higher stage and reproductive and female-specific themes losing it. CKM staging covers almost the entire adult population, with almost 90% of US adults meeting the criteria for stage 1 or above [19]. At first sight, patients in all five CKM stages together raise a general mix of needs, which fits a definition this inclusive. Separated by clinical stage, however, each stage shows a reproducible stage-specific need profile, a distinct mix in which the shared themes hold different shares. At every stage, many of the most frequent themes concern the practical work of obtaining and organizing care.

In a cohort defined by CKM, only about one need in ten falls into the clusters of core CKM conditions, and even at stage 4 these clusters remain a minority. Most of what these patients ask about is not specific to any one syndrome but instead concerns general symptoms, test results, medications and appointments, everyday needs that run alongside CKM and that any digital tool for these patients would have to handle as well. Requests about organizing care have also been reported in other settings and diseases, with medication refills and scheduling requests dominating secure messaging at two Veterans Affairs medical centers [26] and topic modeling at a cancer center finding the same for scheduling and administration [11].

The profiles remain distinct even when the stages are compared at the same age and sex, so they reflect the clinical stage itself, beyond the older and more often male population at the higher stages. In addition, the stages differ not only in what patients ask about but also in how much they ask. The number of needs per patient-year rises with CKM stage and nearly doubles between stage 0 and stage 4, in line with portal messaging that rises with the number of chronic conditions in other populations [27]. The logistical themes hold a nearly constant share of this growing total across stages, so patients at higher stages raise almost proportionally more needs around appointments, prescriptions and the coordination of results, work that studies of treatment burden count as part of living with chronic disease [28].

Patient messages can therefore serve as an underused source for assessing what patients need and for analyzing these needs at the patient’s clinical stage, which can inform the development of digital tools and AI models. Tools built to help address these needs first need to know what patients ask for, and HEARD offers a way to measure it from the messages themselves. The needs measured in this study indicate which topics such tools would have to cover, and a service organized only around the core CKM conditions, for example, would miss much of what its own patients ask for. Furthermore, patients with CKM are not a single group, as a single staging scale runs from adults without risk factors to those with established CVD and patients at early stages differ from patients at later stages in their characteristics and in their specific needs, so tools and services for CKM should take the specifics of each stage into account. This becomes more pressing as resources to answer patient messages are under strain, with inbox volume linked to clinician burnout [29, 30], message volume rising while visit volume does not [3], and language-model drafts of replies at Stanford Health Care easing perceived task load without shortening reply time [23]. An AI assistant could handle the recurring requests about organizing care through standardized responses and pass on clinical needs, such as the cardiometabolic needs that gain share at the higher stages, for clinical review. Adding the clinical context linked to each message could allow answers that take the patient’s clinical history into account. The recurring themes make such structured and partly automated responses conceivable.

Our findings should be interpreted in light of some limitations. Although the study draws on a very large cohort and seventeen years of messages, it comes from a single academic health system, which limits its generalizability. The cohort is Stanford Health Care’s actively engaged portal population with enough clinical data to assign a stage, not a random sample, and comprises 48.4% of the portal-active source cohort and 18.8% of all patients in the data extract. The study sees only needs written into the portal and recovered by the extraction, not those raised by phone, in a visit or by patients outside the portal, and it attributes messages written by relatives or caregivers to the patient. The cohort is older than the general adult population and concentrates established CVD, so the stage distribution is not a prevalence estimate, absolute rates are not nationally representative, and the direction of the gradients is the transportable part. Staging and extraction are retrospective research instruments, applied to a closed historical corpus with one guideline definition across seventeen years, not a deployed tool, with no clinical action attached to their output. The thematic axis is built from extracted needs, not raw messages, and inherits the extraction’s properties, including minor normalization, silent translation of the original wording, some variation between repeated runs, and residual error after validation, such as missed needs. Finally, these are associations, as the stage changes together with treatment, age and other factors in routine care, and this design cannot determine which of them drive the observed differences in need.

Most of living with a chronic disease happens at home, between visits, and the patient portal is where patients write to their care team about what they need in that time. With HEARD, these needs can be extracted at large scale and in the patients’ own words, and applied to CKM with ANCHOR, they add the patient’s side to a syndrome that guidelines define and stage from clinical measurements. From this view, a syndrome that spans almost the entire adult population contains needs that reach far beyond the core CKM conditions, while each stage still shows a specific need profile. Patient-facing services and AI tools for these patients therefore have to cover this breadth and at the same time take the need profile of the patient’s clinical stage into account. In building such tools for chronic diseases, what patients write between visits can fill the gap in knowing what patients actually need from their care team.

## 4 Methods

### 4.1 Study population and data source

This retrospective study analyzed secure portal messages between patients and their care teams at Stanford Health Care, linked by a shared patient identifier that matched every patient in the message export to structured electronic health record data on diagnoses, vital signs, laboratory results and medications. The corpus spans 19 May 2009 to 30 June 2026 and combines two exports of the same messaging system, to mid-2020 and to mid-2026, which agreed before fusion to 99.80% in volume for the pipeline-relevant message type and to 99.83% in patient identifiers.

Every patient with enough clinical data to be assigned a CKM stage (§4.5) was staged, without selection by specialty, diagnosis, or department. The data are a research export of the institution’s electronic health record, restricted to records released for research use; the investigators had access to the complete export, and every further selection was made by the study (Fig. 5). The analytic frame comprised the 792,962 adults alive at the time of export with research consent, codable clinical data, meaning any cardiometabolic measurement, diagnosis, or medication present before staging, and at least one message in the medical advice request channel (§4.3). Of them, 780,114 had at least one messaging episode in a calendar year with an assignable stage and formed the messaging corpus. Analyses of needs per patient-year used the 603,327 whose own messages yielded at least one extracted need (Supplementary Note 1). Across their patient-years, median age rises from 40 years at stage 0 to 71 at stage 3 and 69 at stage 4, and the female share falls from 74.4% at stage 0 to 45.8% at stage 4.

**Figure 5:**
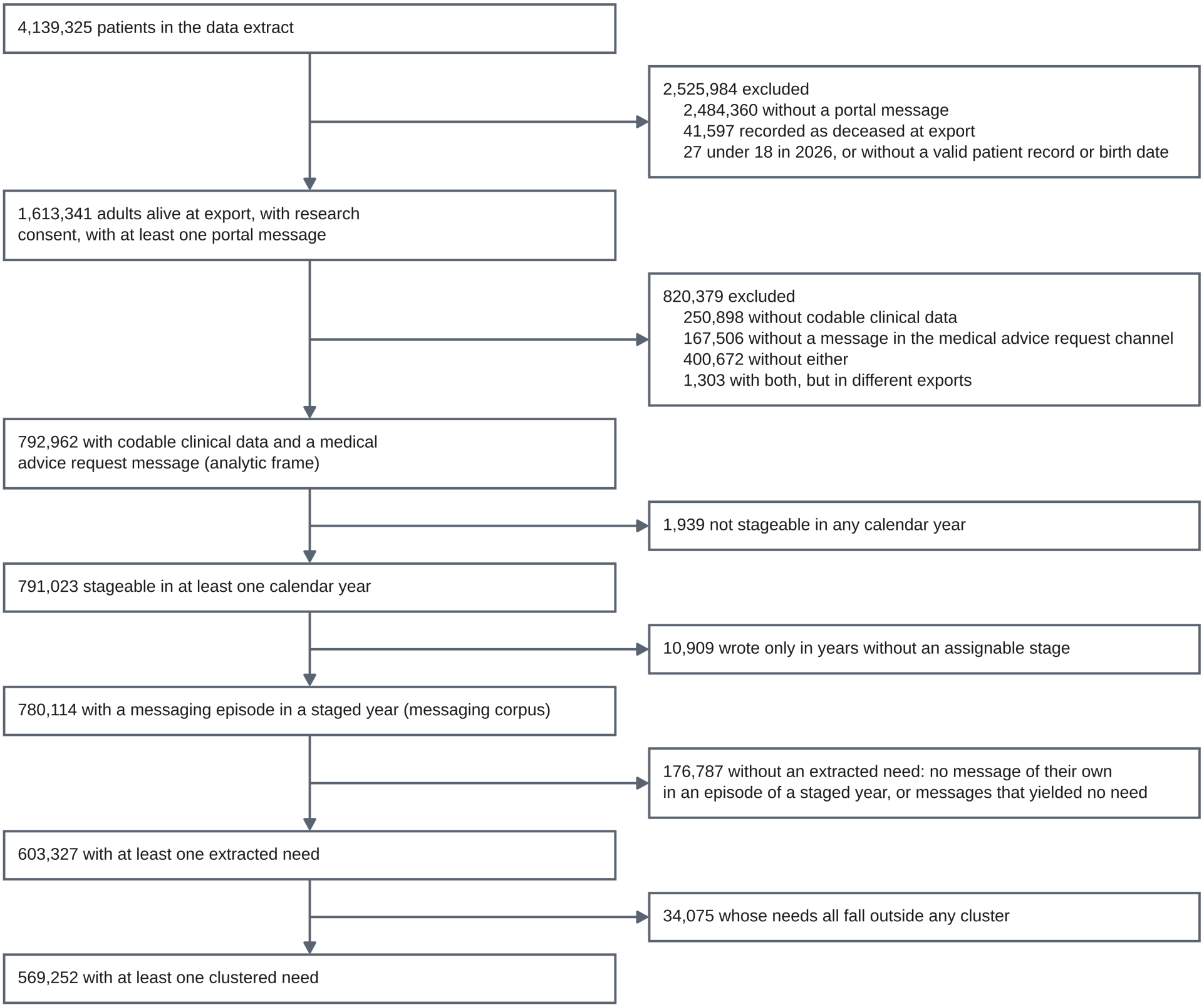
Flow of patients from the data extract to the analytic cohorts. Boxes on the left give the patients remaining after each step, boxes on the right the patients excluded at that step and the reasons. Research consent was a condition of the data export. The analytic frame requires codable clinical data and a message in the medical advice request channel within the same message export.

Reporting follows the RECORD statement for routinely collected health data [31] and, for the extraction model, the TRIPOD-LLM guideline [32]; the completed checklists are given in Supplementary Note 5.

The study was approved by the Stanford University institutional review board (protocol #72208), which waived study-specific informed consent and Health Insurance Portability and Accountability Act (HIPAA) authorization, and was conducted in accordance with the Declaration of Helsinki; the cohort was restricted to patients who had agreed to research use of their records. All analyses ran inside the institutional research enclave; no record-level data left it. The study was not prospectively registered and no separate study protocol was prepared; the analytical methods and standardizations are described in §4.6.

### 4.2 Analysis pipeline

Reading what patients need against their disease state over time requires two things the health record does not hold in usable form: the needs themselves, extracted from free-text messages, and a disease stage for every patient and calendar year. Two components provide them, each reusable outside this study (Fig. 1).

HEARD (Health-need Extraction And Retrieval from Dialogue) is a modular large-language-model pipeline that extracts patient needs and their corresponding provider responses from clinical message threads, running entirely on an open-weight model inside the health system’s secure environment. The model performs only faithful extraction and decontextualization, while semantic analysis and thematic clustering are deferred to an exchangeable downstream step (§4.4).

ANCHOR (ANnually-anchored CHronological Ordering of Risk) converts a staged clinical guideline into a longitudinal disease-state time series by applying an algorithmic translation of the guideline uniformly across patients and calendar years. Each patient is re-evaluated once a year at a fixed anchor date, with a bounded lookback, so that stage attaches to dated events and not to a person. The CKM guideline is a replaceable rule set; the anchoring mechanism applies to any staged condition with a longitudinal record (§4.5).

### 4.3 HEARD: a complete patient-need extraction pipeline for clinical messages

HEARD has two components: preprocessing that reconstructs complete conversation episodes from raw messages, and extraction of patient-expressed needs with their provider responses.

#### From raw messages to episodes

The message base comprises patient medical advice requests, the portal channel through which patients address their care team directly; automated reminder and administrative types never enter. Line fragments are reassembled chronologically, empty bodies and exact duplicates (same patient, timestamp, direction and text) removed, rich-text markup decoded, embedded images removed, and quoted history stripped deterministically, so that quoted text cannot be extracted again as a new need.

The export links messages into threads only where the reply feature was used, and only 16 of 40,678,889 threads contain more than one change of direction. HEARD therefore chains threads into episodes that keep the exchange around one concern together without handing the model a patient’s entire message history.

Threads are chained in two ordered steps. The first is temporal and directional, where direction means a change in who is writing. Opposite-direction threads are chained within seven days, a window derived from the 99th percentile of within-thread provider response times (181 hours in 44,862 two-message strands), and same-direction threads within 15 minutes, the elbow of their gap distribution, which captures the afterthought a patient sends minutes later; shortening this window to 5 minutes or extending it to 30 changes only about 1% of episodes. Everything else starts a new episode.

Because time and direction alone would chain distinct concerns raised within the same window, the second step tests every chained boundary against the thread subject, an independent content signal. A continuation prefix (“RE:”) verifies the boundary in 69.5% of candidate transitions, a changed informative subject splits the episode in 20.0%, and the 10.5% left uncertain by generic dropdown categories are conservatively kept chained, since extraction separates distinct needs within one episode anyway.

Chaining converts 55,255,738 deduplicated messages in 40,678,889 threads into 22,368,960 episodes in staged years, 66.9% of them a single thread. An episode enters extraction when its calendar year, taken from the start date, carries an assignable CKM stage (§4.5) and it contains at least one patient-authored message. These episodes hold 45,835,140 messages, 25,040,005 of them written by patients. Provider-only episodes remain on record and carry no need by construction.

#### The extraction layer

Extraction used Llama-3.3-70B-Instruct, an open-weight model of the Llama 3 family [33], whose pretraining data extend to the end of 2023 [34], in a publicly released checkpoint quantized to 4 bits with GPTQ [35] and applied without fine-tuning; it was selected among open-weight models with strong performance in clinical information extraction [36, 37]. It was served with vLLM [38] on up to 32 on-premise L40S GPUs, with greedy decoding at temperature 0, no sampling penalties and a maximum output of 2,500 tokens, and required about 3,200 GPU-hours over about eight days. No message text and no patient identifier left the secure environment, and no external service was called at any point.

The input is exclusively the reconstructed episode transcript, role-tagged and dated, capped at about 3,700 characters. No structured record enters it, by design. Long and irrelevant context degrades retrieval from intermediate positions [39], every input token multiplies across millions of episodes, and needs and stages stay apart at this layer and are joined only afterwards, which avoids circularity. Clinical context changes nothing about the need a patient raised; it becomes relevant only one step later, for analysis.

The HEARD prompt, given in full as Supplementary Data 1, was developed over eight versions, each tested on a subsample of episodes, and its final version was validated by two physicians. It defines the model’s role and the transcript format, includes an anti-leakage paragraph, and states the task in one sentence: extract every distinct need the patient raises, not only the most salient one, where a need is an explicit question, an implied concern the patient is seeking help with, or a request. A do-not-extract list names what does not count, such as the patient’s answers to a provider’s question, statements of intent and pleasantries, and a final guard requires every extracted need to be traceable to asking language in a patient message of the episode.

Extraction follows an enumerate-then-render design. The first step lists every distinct need as a short plain phrase; the second renders each item, in the same order, into one structured record. A single-step prompt would commit to the most salient need and lose the others in dense episodes, so the enumeration both improves recall and provides a directly checkable completeness constraint. Each record carries five fields. The *canonical need* is a standalone, identifier-free rendering under an explicit minimum-transformation instruction, with nothing added, inferred, embellished or omitted; it is the substrate of clustering and of every analysis. *Mentioned specifics* hold the concrete particulars the patient stated, such as doses, values or timeframes, moved out of the canonical text so that the need stays clusterable without losing information. *Need type* assigns one of nine fixed categories plus a short descriptor, an independent external signal for the later family assignment. The *provider answer* is the specific reply to exactly that need, drawn only from the provider turns of the episode and null when none addresses it, in which case the need remains in the clustering but leaves every analysis of need-and-answer pairs. *Answer status* records whether such an answer was found, as answered, deferred or not answered. Identifiers are scrubbed inline from both text fields, while clinical content is never removed, and the answer deliberately stays whole to preserve the provider’s full medical depth.

The output is bound by a contract of one JSON object with exactly two fields, the enumerated list and the structured records, of identical length and order. Of the 14,669,000 episodes sent to extraction, 99.97% parsed cleanly and 27 failed entirely and contribute no needs; no record was removed after parsing, so the denominators are unaffected (Supplementary Note 2).

Six worked examples, each addressing one observed failure class (Supplementary Data 1), are supplied as user-and-assistant chat turns and not embedded in the instruction text, where they are more readily echoed back into the output. One example topic is deliberately rare, so that any spill of example content into the output is immediately visible. Every extracted provider answer was then screened automatically against the few-shot answers, and each match was adjudicated against its own episode transcript; 146 of the 19,592,448 records carried a reply that reproduced prompt text absent from the transcript. Excluding all 687 needs from the 146 affected episodes and 78 records with an empty canonical need leaves 19,591,683 for the analysis.

Extraction and semantic analysis thus remain separate steps that never see each other, so each can be audited on its own.

### Validation of the extraction

The extraction was audited on 301 extracted needs in 163 episodes from 163 patients, drawn at random from the 11,067,021 staged episodes with at least one extracted need, within 15 strata of stage and episode length. Two physicians, both board-certified in internal medicine, read every episode independently, blinded to each other and to the patient’s stage, with the full transcript beside its extracted needs, and judged for each need whether it reproduced what the patient asked, whether the extracted answer was supported by the transcript and held its core, and whether its status was correct, and for each episode whether the patient had raised a need that the extraction missed (Supplementary Note 2). Estimates for the corpus weight each stratum by its share of these episodes and are reported for each physician separately (§2.1; Supplementary Table 3). Status errors ran almost entirely in one direction, with 22 of the 26 judgments setting the status too low, mostly an answered need recorded as deferred or a deferred need recorded as not answered. This follows the prompt’s rule-in design, under which a status records only what the transcript states, so that the need-and-answer pairs stay clean.

### 4.4 Clustering: from patient needs to recurring themes

Clustering proceeds by embedding, dimensionality reduction and cluster resolution, as in BERTopic [40], followed by the naming and family assignment of the clusters.

#### Embedding

The substrate is the *canonical need*, free of the greetings, narratives and multi-concern bodies that would otherwise dominate an embedding of raw text. Exact duplicates are removed for the cluster-finding step only, because identical strings form zero-distance point masses that distort a density estimate; every need then receives the label found on its unique text, and all reported sizes, proportions and cross-tabulations are computed on the full set. Frequently expressed concerns still form dense regions through their near-duplicates. All 18,009,341 unique texts were embedded in one pass with the sentence transformer all-MiniLM-L6-v2 [41, 42] (384 dimensions, L2-normalized).

#### Dimensionality reduction

Uniform Manifold Approximation and Projection (UMAP) [43] projects these vectors to 10 dimensions while preserving the local neighborhood structure, because density-based clustering performs better after such a reduction [44] (n_neighbors 30, min_dist 0.0, cosine metric, fixed random seed).

The reduction was fitted on all 18,009,341 texts, because a sample fit would distort that local density.

#### Cluster resolution

Hierarchical Density-Based Spatial Clustering of Applications with Noise (HDBSCAN) [45] clusters the 10-dimensional coordinates (min_samples 10, Euclidean metric), finding clusters of variable size and leaving points in no dense region as noise. The *min_cluster_size* was swept over 11,000, 22,000, 34,000, 45,000, 60,000 and 90,000, each read on cluster count, noise share, cluster sizes, persistence and a coherence review of twelve randomly drawn needs from each of the 15 largest clusters at the three shortlisted settings, 34,000, 45,000 and 60,000. At 34,000 each of these clusters read as a concrete, individually nameable theme, while coarser settings merged distinct ones, with the laboratory cluster absorbing result notification and interpretation. The setting yields 115 clusters, with 38.8% of unique texts left as noise (37.0% of corpus needs), a largest cluster of 409,648 distinct texts (2.27%), and a mean persistence of 0.135.

The clustering was repeated five times with varied random seed, and each run was compared with the reference partition by the Adjusted Rand Index [46], computed once over the distinct needs both runs of a pair assign to a cluster and once over all distinct needs including the unclustered, which separates instability of the themes from movement of the boundary between a theme and a one-off concern, and by the Jaccard overlap of the twenty largest clusters.

Clustering sees only the embeddings. No CKM stage, clinical context or patient metadata enters it, so the thematic axis arises fully independent of the disease axis, which is the core of the design.

#### Cluster naming and family assignment

Clusters are the data-driven analytic units, found freely and independently; families are an interpretive layer, formed by aggregating them afterwards. Families group clusters by the aspect of care they concern, such as reaching care, medication, diagnostics, monitoring or symptoms, not by the condition a drug or test serves, and cannot be inferred from the geometry, because lexical adjacency and clinical belonging are different relations. Names and families were therefore assigned manually from three signals laid out side by side for each cluster (Supplementary Note 3, Supplementary Table 4, Supplementary Data 2). The first is the mix of the nine *need type* categories, assigned during extraction and therefore from outside the embedding space; the second is a keyword signature, the eight terms scored highest, after stop-word removal [47], by their smoothed log ratio against the corpus baseline, adapted from [48], weighted by their within-cluster frequency [49]; the third is a direct reading of twelve randomly drawn canonical needs.

Needs the clustering assigns to no cluster lie in no region dense enough to form one at this resolution; they are carried as their own explicit group and not dropped.

Separately from the families, each theme is also classified by CKM relevance. It counts as CKM relevant when it concerns a condition of the CKM definition or its drugs, measurements or examinations, which 12 themes do; 13 further themes could concern CKM without being confined to it, and the share is reported with and without them and under every alternative assignment (Supplementary Note 3). For the share across all needs, the same rule was applied to 400 randomly drawn needs outside any cluster, and both groups were weighted by their size.

Every share and distance reported here is computed on cluster membership, while families provide an interpretable aggregation. One exception in reporting is worth noting, since the map separates needs about GLP-1 receptor agonists into two clusters that differ lexically, by brand family instead of any clinical feature. The map therefore keeps all 115 clusters, while every analysis that counts, ranks or names themes reads the two as one and runs on 114, with rates summed before any ratio is formed. The layer is exchangeable, and another theme-finding method could replace it without changing the upstream extraction.

### 4.5 ANCHOR: a complete algorithmic staging pipeline for longitudinal records

ANCHOR has two components: an algorithmic implementation of the staging guideline, and an annual anchoring procedure that converts its output into a longitudinal disease-state time series.

#### Operationalizing the 2026 guideline

Staging follows the 2026 CKM guideline of the AHA, the American College of Cardiology (ACC), the American Diabetes Association (ADA) and the American Society of Nephrology (ASN) [18], which updates the construct introduced in the 2023 AHA Presidential Advisory [17]. Relevant to implementation, the guideline specifies the eGFR-by-albuminuria combinations that define each stage, raises the hypertriglyceridemia threshold from 135 to 150 mg/dL, and sets numeric thresholds for two stage-3 routes, coronary artery calcium and the 10-year PREVENT-predicted cardiovascular risk (Predicting Risk of cardiovascular disease EVENTs) [50] (Table 1). The guideline divides stage 4 into stage 4a, without kidney failure, and stage 4b, with kidney failure, whereas our implementation analyzes it as one state.

**Table 1:** CKM staging criteria as implemented. The analytical staging rules used, following the AHA/ACC/ADA/ASN 2026 guideline. Assignment is strictly hierarchical: the highest stage whose criterion is met. Evaluation order is stage 4, then stage 3, then UNCODABLE, then stages 2, 1 and 0. The complete diagnosis-code, laboratory and medication lists behind each criterion are part of the released staging specification (Code availability).

| **Criterion** | **Definition as implemented** |
|---|---|
| **STAGE 4: clinical CVD** |  |
| Coronary heart disease | diagnosis (ICD I20 to I25) |
| Stroke or cerebrovascular disease | diagnosis (ICD I60 to I69) |
| Peripheral artery disease | diagnosis (ICD I70.2, I73.9) |
| Coronary revascularization | diagnosis code for prior revascularization (ICD Z95.1, Z95.5, Z98.61), as an ASCVD proxy |
| Heart failure | diagnosis |
| Atrial fibrillation | diagnosis (ICD I48.x) |
| Kidney failure | eGFR below 15, chronic dialysis (Z99.2), transplant (Z94.0), or ESKD (N18.5, N18.6) |
| Subdivision | Stage 4b is clinical CVD with kidney failure; Stage 4a is clinical CVD without it. Kidney failure without clinical CVD is stage 3 |
| **STAGE 3: subclinical CVD, very high risk CKD, or high predicted risk** |  |
| Subclinical coronary atheroscle-rosis | coronary artery calcium Agatston at or above 100, from radiology reports |
| Coronary catheterization or CT angiography | not structurally operationalizable |
| Ankle brachial index | below 0.9 without claudication |
| **Criterion** | **Definition as implemented** |
| Pre heart failure biomarkers | NT-proBNP at or above 125 pg/mL; hs-cTnT at or above 14 ng/L in women and 22 ng/L in men; hs-cTnI at or above 10 ng/L in women and 12 ng/L in men. Ambulatory values only |
| Echocardiographic parameters | not structurally operationalizable |
| Very high risk chronic kidney dis-ease | eGFR 45 to 59 with UACR at or above 300; eGFR 30 to 44 with UACR at or above 30; eGFR below 30; or diagnosis (ICD N18.4) |
| Kidney failure without clinical CVD | kidney failure as defined under stage 4, in a patient-year meeting no stage 4 crite-rion |
| High predicted cardiovascular risk | PREVENT 10 year total CVD at or above 20%, base model |
| **UNCODABLE** |  |
| No codable data | no measured value and no relevant diagnosis or medication in scope. Evaluated after stages 4 and 3, so a patient-year with a positive calcium score, biomarker or predicted risk but no measured values is Stage 3 |
| **STAGE 2: metabolic risk factors or moderate to high risk CKD** |  |
| Hypertension | diagnosis (ICD I10 to I15), an active antihypertensive, or at least two outpatient encounters at or above 130/80 mm Hg |
| Type 2 diabetes | diagnosis (ICD E11.x), an active glucose lowering agent, HbA1c at or above 6.5%, fasting glucose at or above 126 mg/dL, or 2 hour OGTT at or above 200 mg/dL |
| Hypertriglyceridemia | triglycerides at or above 150 mg/dL, or diagnosis (ICD E78.1, E78.2) |
| Metabolic syndrome | diagnosis (ICD E88.81), or three or more of: BMI at or above 30 (substituting waist circumference); HDL below 40 mg/dL in men or 50 mg/dL in women; triglycerides at or above 150 mg/dL or a hypertriglyceridemia diagnosis; blood pressure at or above 130/80 mm Hg, a hypertension diagnosis or an active antihypertensive; fasting glucose at or above 100 mg/dL, HbA1c at or above 5.7%, a diabetes or prediabetes diagnosis, or an active glucose lowering agent |
| Moderate to high risk chronic kidney disease | eGFR at or above 60 with UACR at or above 30; eGFR 45 to 59 with UACR below 300; eGFR 30 to 44 with UACR below 30; or diagnosis (ICD N18.1 to N18.3) |
| **STAGE 1: excess or dysfunctional adiposity** |  |
| Overweight or obesity | BMI at or above 25 kg/m2, or at or above 23 kg/m2 for Asian ancestry |
| Obesity diagnosis | diagnosis (ICD E66.x) |
| Abdominal obesity | waist circumference is substituted by BMI |
| Prediabetes or dysglycemia | HbA1c 5.7 to 6.4%, fasting glucose 100 to 125 mg/dL, 2 hour OGTT 140 to 199 mg/dL, or diagnosis (ICD R73.x) |
| **STAGE 0: no CKM risk factors** |  |
| No criterion met | codable data present and no criterion of stages 1 to 4 met. Reported separately from UNCODABLE and never merged with it |

We translated each criterion into deterministic set-based SQL rules over diagnoses and ICD codes, laboratory values, medication orders, and vital signs (Table 1). Where more than one source could establish a criterion, multi-source OR-logic was used, so that obesity, for example, follows from either a diagnosis or a measured BMI and not from coding alone. Measured values passed plausible-range and sentinel-value filters. Waist circumference was not structurally available and was represented throughout by BMI; coronary catheterization, CT angiography and echocardiographic parameters could not be operationalized, so the imaging route rests on coronary artery calcium and the ankle-brachial index.

Coronary artery calcium was not a structured field and was extracted from radiology reports by a deterministic regular-expression algorithm, not a language model, keeping the staging input auditable. Validated on 302 reports (Supplementary Note 6), it reached a positive predictive value of 98.1% (95% CI 95.2 to 100) at a sensitivity of 84.3% (95% CI 74.2 to 92.6), so the calcium-defined group is clean and conservatively sized, and an unrecovered score can never raise a patient’s stage. A positive score was anchored to the scan date and treated as absorbing.

For the pre-heart-failure biomarkers [17, 18, 51], only ambulatory measurements counted, because these markers are predominantly ordered in acute settings where an elevation reflects the presentation and not the subclinical state (Supplementary Note 6). The predicted-risk route implemented the published PREVENT-CVD equation [50] (Supplementary Note 6) for ages 30 to 79, recomputed each calendar year and not carried forward.

Stage assignment was hierarchical, with each patient-year tested against stage 4, stage 3, UNCODABLE, stage 2, stage 1 and stage 0 in that order, stopping at the first match (Table 1). UNCODABLE follows stages 4 and 3 so that a patient-year without measured values but with a positive calcium, biomarker or risk result remains stageable. Stage 0 required codable data with no criterion for stages 1 to 4, so that absence of measurement is not read as health. Missing information disabled only its own route, leaving every other criterion to contribute.

#### Annual anchoring

Annual anchoring followed two rules. First, diagnoses, laboratory values and measurements entered a stage only if dated at or before its anchor. Second, chronic diagnoses counted from the year of their first recorded occurrence onward and never for earlier years, whereas measured values and medication activity were re-evaluated within a bounded lookback.

Each patient was re-staged retrospectively on 31 December of every calendar year with a 24-month lookback for measured values and medication activity (Fig. 6), so a year’s stage rests on everything recorded by its end. The two-year window is consistent with the two-year criteria of electronic health record (EHR)-based diabetes surveillance [52]; shorter windows developed for other purposes, such as mortality risk adjustment [53], would under-ascertain prevalent disease. The year layer assigns every patient in the analytic frame a row for every calendar year their export covers, 8,823,454 patient-years among 792,962 patients, of which 3,789,891 carry no stage, 2,998,471 a stage but no extracted need, and 2,035,092 both, which enter the analyses of needs per patient-year. The patient-years without a stage held no codable clinical data, and the episodes that fall in them, 402,547 of 22,771,507 (1.8%), were not analyzed. Rates per patient-year are computed over these patient-years, in which the patient raised at least one need.

**Figure 6:**
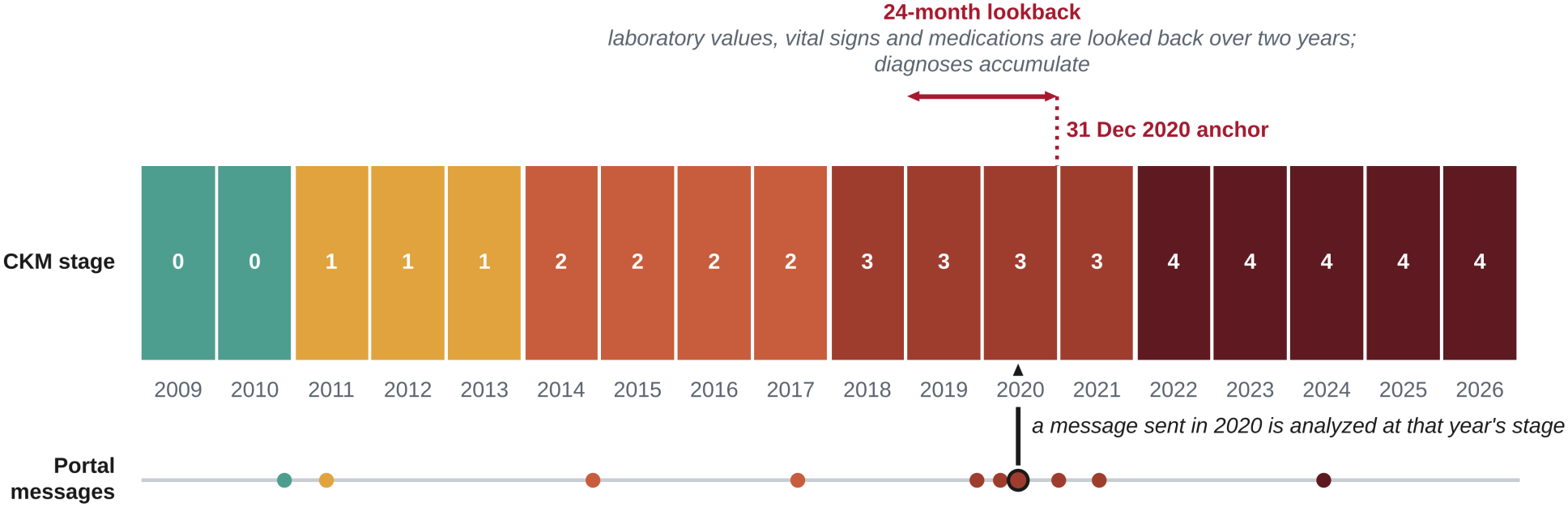
Year-layered CKM staging: one patient’s stage, assessed for each calendar year. The staging algorithm is re-evaluated retrospectively at a 31 December anchor for every calendar year. Time-varying measurements and medication activity are evaluated over the preceding 24 months (red double-headed arrow, ending at the anchor, red dotted line), while chronic diagnoses accumulate from their first recorded occurrence. A message is analyzed at the stage of its own year (circles on the lower line, colored by the stage of their year; the black arrow links the outlined 2020 message to that year’s stage). The trajectory is illustrative and does not represent a real patient. CKM, cardiovascular-kidney-metabolic.

Through anchoring, every message inherits the stage of its own calendar year. Because staging is recomputed from the historical record, the same contemporary definition applies across the entire seventeen-year observation window, including years that predate both the 2026 guideline and the PREVENT equations on which part of it depends.

### 4.6 Statistics and reproducibility

#### Reporting approach

Results are reported as effect magnitudes, that is, shares, rank correlations, rates per patient-year and their ratios. No hypothesis tests are reported, because at 12.3 million clustered needs the *p*-value of the cluster-by-stage table is numerically zero and carries no information about magnitude. Intervals are 95% confidence intervals, Wilson score intervals for proportions counted in a sample and percentile intervals from 2,000 stratified bootstrap replicates for weighted estimates (Supplementary Notes 2 and 6).

#### Cross-sectional composition

The compositional analysis measures the share each of the 114 themes holds, of the corpus as a whole and of each stage’s needs, per need and per patient-year; the per-patient-year profile is the mean of the within-patient-year shares, so that patients who write a great deal do not dominate it. Two profiles are compared by their total variation distance, which is zero for identical profiles and one for disjoint ones, and by the Spearman rank correlation of the cluster shares. Splitting the cohort at random into halves gives a reproducibility floor, the distance of a stage from itself. The profiles are recomputed by direct standardization at a common distribution of age and sex and, separately, of clinical contacts per patient-year and of calendar years, among women within age bands for the reproductive themes, and on the patients whose clustered needs fall in more than one stage, where stable differences between patients carry less weight (Supplementary Note 4). Within-stage shares always sum to 100%, so a difference between stages describes each stage’s distribution and not a change in rates, and a cluster that merely holds its share while volume rises is in fact growing. As a second cross-sectional view, each stage was clustered on its own (Supplementary Note 3).

#### Software

All steps ran in Python 3.11 with vLLM 0.21.0, sentence-transformers 5.5.0 on PyTorch 2.6.0, umap-learn 0.5.12 with pynndescent 0.6.0, hdbscan 0.8.44, pandas, NumPy and DuckDB. Random seeds are fixed, and the complete environment of every step is pinned in lock files in the archived release (Code availability).

#### Use of large language models

Within HEARD, an open-weight model performed the extraction, running locally on institutional hardware. Separately, large language models assisted with wording and code during manuscript preparation; they did not determine the study design, the scientific interpretation or any analytical decision. The authors reviewed all generated material and take full responsibility for the manuscript and for every number reported.

## Data Availability

The patient-message corpus cannot be shared: it contains identifiable clinical communications held under an institutional review board protocol that does not permit record-level data to leave the institution. Aggregate results supporting the findings are reported in the manuscript and the Supplementary Information. What the corpus makes possible rests on the pipelines and not on these particular messages, and both are released open source so that an equivalent corpus can be built wherever portal messages are held.

https://github.com/SchmiedmayerLab/HEARD-ANCHOR

https://doi.org/10.5281/zenodo.25262006

## Code availability

ANCHOR and HEARD, together with the analysis code for this study, are publicly available at https://github.com/SchmiedmayerLab/HEARD-ANCHOR; the version used here is archived as release 0.1.0 (https://doi.org/10.5281/zenodo.25262006). The release includes the staging specification with the complete diagnosis-code, laboratory and medication lists, the extraction prompt (also provided as Supplementary Data 1), the model checkpoint and its revision, the clustering parameters, the assignment of clusters to families, and the scripts that produce the figures and tables reported here.

## Acknowledgments

F.R. was supported by grants from the National Heart, Lung, and Blood Institute of the National Institutes of Health (R01HL168188, R01HL167974, R01HL169345, R01HL173866 and K24HL183708) and from the Doris Duke Foundation (2022051). B.M.E. was supported by grants from the European Union’s Horizon Europe Research and Innovation Programme in the dAIbetes project (number 101136305), the AIM-SAFE project (number 101287214) and the European Union’s Digital Europe Grant Testing and Experimentation Facility for Health AI and Robotics (TEF-Health, number 101100700). B.M.E. was further supported by the Deutsche Forschungsgemeinschaft (German Research Foundation), SFB 1483, Project-ID 442419336, EmpkinS. E.L. is supported by National Institutes of Health grants K24AR075060, K12TR004930 and R01AR082109. D.S.K. is supported by the Robert A. Winn Excellence in Clinical Trials Career Development Award, the American Heart Association (AHA) Career Development Award (AHA 25CDA1436622), the American Diabetes Association (ADA) Pathway to Stop Diabetes Initiator Award (7-25-INI-11), the Locke Family Charitable Trust Award, and the Kaylor Award. The other authors received no specific funding for this work. The funders played no role in study design, data collection, analysis and interpretation of data, or the writing of this manuscript. The content is solely the responsibility of the authors and does not necessarily represent the official views of the National Institutes of Health.

## Author contributions

M.C.L.: Conceptualization, Data curation, Formal analysis, Investigation, Methodology, Project administration, Software, Validation, Visualization, Writing – original draft, Writing – review & editing. J.H.: Validation, Writing – review & editing. S.S.: Validation, Writing – review & editing. S.N.: Writing – review & editing. E.L.: Writing – review & editing. D.S.K.: Writing – review & editing. A.T.S.: Resources, Writing – review & editing. D.J.M.: Writing – review & editing. E.A.: Writing – review & editing. B.M.E.: Supervision, Writing – review & editing. F.R.: Funding acquisition, Methodology, Supervision, Writing – review & editing. P.S.: Conceptualization, Funding acquisition, Methodology, Project administration, Supervision, Writing – original draft, Writing – review & editing.

## Patient and public involvement

No patients or members of the public were involved in the design, conduct, reporting or dissemination of this study.

## Abbreviations

ACC: American College of Cardiology
ADA: American Diabetes Association
AHA: American Heart Association
AI: artificial intelligence
ANCHOR: ANnually-anchored CHronological Ordering of Risk
ASCVD: atherosclerotic cardiovascular disease
ASN: American Society of Nephrology
BMI: body mass index
CI: confidence interval
CKD: chronic kidney disease
CKM: cardiovascular-kidney-metabolic
CT: computed tomography
CVD: cardiovascular disease
ECG: electrocardiogram
eGFR: estimated glomerular filtration rate
EHR: electronic health record
ENT: ear, nose and throat
ESKD: end-stage kidney disease
GLP-1: glucagon-like peptide-1
GPU: graphics processing unit
HbA1c: glycated hemoglobin
HDBSCAN: Hierarchical Density-Based Spatial Clustering of Applications with Noise
HDL: high-density lipoprotein
HEARD: Health-need Extraction And Retrieval from Dialogue
HIPAA: Health Insurance Portability and Accountability Act
hs-cTnI: high-sensitivity cardiac troponin I
hs-cTnT: high-sensitivity cardiac troponin T
ICD: International Classification of Diseases
JSON: JavaScript Object Notation
NT-proBNP: N-terminal pro-B-type natriuretic peptide
OGTT: oral glucose tolerance test
PREVENT: AHA risk equations for ten-year cardiovascular risk
SQL: Structured Query Language
UACR: urine albumin-to-creatinine ratio
UMAP: Uniform Manifold Approximation and Projection

