## Supplementary Information for "Extracting what patients need from portal messages across cardiovascular-kidney-metabolic stages"

[1]Division of Computational Medicine, Department of Medicine, Stanford University, Stanford, CA, USA
[2]Institute for Artificial Intelligence in Medicine, LMU University Hospital, LMU Munich, Munich, Germany
[3]Division of Cardiovascular Medicine and Cardiovascular Institute, Stanford University, Stanford, CA, USA
[4]Center for Digital Health, Stanford University, Stanford, CA, USA
[5]Division of Cardiology, Department of Medicine, University of Washington, Seattle, WA, USA
[6]Division of Cardiovascular Medicine, Department of Medicine, University of California, Los Angeles, CA, USA
[7]Stanford Prevention Research Center, Stanford University, Stanford, CA, USA
[8]Institute of AI for Health, Helmholtz Munich, Munich, Germany
[†]These authors jointly supervised this work.
Correspondence: Matthias C. Lutz, lutzmat@stanford.edu, ORCID 0009-0003-6104-260X


#### Contents


Supplementary Note 1: Cohort characteristics, follow-up and portal use over time (Supplementary Table 1, Supplementary Fig. 1)

Supplementary Note 2: The extraction prompt, the audit and answer status (Supplementary Tables 2 and 3)

Supplementary Note 3: Cluster names, families, CKM relevance and clustering by stage (Supplementary Tables 4 and 5)

Supplementary Note 4: Cross-sectional profiles (Supplementary Tables 6 to 8)

Supplementary Note 5: Reporting checklists (Supplementary Tables 9 and 10)

Supplementary Note 6: Stage assignment from coronary artery calcium, biomarkers and predicted risk

Supplementary Data 1 (separate file): The complete extraction prompt

Supplementary Data 2 (separate file): Evidence for the name and family of each cluster

### Supplementary Note 1: Cohort characteristics, follow-up and portal use over time

Supplementary Table 1 characterizes the panel by stage, the 603,327 patients and 2,035,092 staged patient-years with at least one need. Median age rises from 40 years at stage 0 to 71 at stage 3 and 69 at stage 4, and the female share of patient-years falls from 74.4% to 45.8%, crossing parity between stages 2 and 3. From stage 0 to stage 4, the English-preferred share falls from 96.9 to 92.5%, the White share of patient-years rises from 55.5 to 63.9% and the Asian share falls from 23.1 to 18.3%. Sex is missing for about 0.1% of patient-years.

Patients contribute a mean of 3.37 staged patient-years to the panel, median 2; 25.6% reach five years and 5.0%, 30,467 patients, reach ten. Supplementary Fig. 1a connects each patient's first recorded stage to their last.

Portal use changed over the study period [1]. Episode volume rises from 3,113 episodes in 2009 to about 3.4 million in 2025, with 3,299,224 included episodes and 4,118,036 needs from the eleven years up to 2019 and 19,069,736 episodes and 15,473,647 needs from the six and a half years since 2020. Messages also became shorter, as the median patient message halved with the pandemic, from 695 characters in 2019 to 368 in 2020, fell to 298 in 2021 and has stayed near 290 since. Among patients who sent at least one message in a year, the share at stage 4 holds near 17% from 2011 to 2019 and rises to 26.6% by 2026, while stage 2 falls from 56.0 to 39.1% (Supplementary Fig. 1b). On either side of 2020 the shares move gradually. Across the single step from 2019 to 2020, the messaging population grew from 170,219 to 293,111 patients, stage 2 fell from 47.0 to 41.7%, stages 0 and 1 together rose 5.5 points and stage 4 held, 17.3 against 17.1%, so that step reflects a change in who was writing, not progression along the continuum. Three themes barely existed before 2020. Video visits and telehealth, COVID-19 and glucagon-like peptide-1 (GLP-1) receptor agonists, together 573,182 needs, each draw at least 90% of their needs from the years since 2020, against 78.6% of clustered needs as a whole. No theme disappeared, and even the cluster with the smallest share of post-2020 needs still draws 68.8% of them from those years.

| Stage | Patient-years | Patients | Median age (IQR) | Female % | English % | Race, n (%) | Staged in 2025, n (%) |
|---|---|---|---|---|---|---|---|
| 0 | 324,436 | 156,030 | 40 (30–54) | 74.4 | 96.9 | White 180,064 (55.5)<br>Asian 75,083 (23.1)<br>Black 5,663 (1.7)<br>Pacific Islander 1,383 (0.4)<br>Native American 885 (0.3)<br>Other 38,743 (11.9)<br>Unknown 22,615 (7.0) | 84,777 (14.2) |
| 1 | 330,972 | 167,200 | 43 (34–55) | 64.6 | 96.6 | White 154,987 (46.8)<br>Asian 94,448 (28.5)<br>Black 10,589 (3.2)<br>Pacific Islander 2,273 (0.7)<br>Native American 1,455 (0.4)<br>Other 48,424 (14.6)<br>Unknown 18,796 (5.7) | 112,637 (18.9) |
| 2 | 888,995 | 309,470 | 55 (43–66) | 59.4 | 95.5 | White 493,506 (55.5)<br>Asian 198,973 (22.4)<br>Black 34,331 (3.9)<br>Pacific Islander 8,143 (0.9)<br>Native American 4,083 (0.5)<br>Other 111,896 (12.6)<br>Unknown 38,063 (4.3) | 232,741 (39.0) |
| 3 | 64,365 | 27,791 | 71 (58–76) | 49.7 | 92.2 | White 36,086 (56.1)<br>Asian 14,109 (21.9)<br>Black 3,074 (4.8)<br>Pacific Islander 656 (1.0)<br>Native American 292 (0.5)<br>Other 8,226 (12.8)<br>Unknown 1,922 (3.0) | 17,905 (3.0) |
| 4 | 426,324 | 122,956 | 69 (59–77) | 45.8 | 92.5 | White 272,299 (63.9)<br>Asian 77,813 (18.3)<br>Black 13,927 (3.3)<br>Pacific Islander 3,653 (0.9)<br>Native American 1,879 (0.4)<br>Other 46,151 (10.8)<br>Unknown 10,602 (2.5) | 147,980 (24.8) |
| Total | 2,035,092 | 603,327 | 55 (40–68) | 59.5 | 95.2 | White 1,136,942 (55.9)<br>Asian 460,426 (22.6)<br>Black 67,584 (3.3)<br>Pacific Islander 16,108 (0.8)<br>Native American 8,594 (0.4)<br>Other 253,440 (12.5)<br>Unknown 91,998 (4.5) | 596,040 (100) |

Supplementary Table 1: **Patient characteristics by stage.** Panel patient-years are calendar years in which a staged patient wrote at least one need, 2009 to 2026. A patient contributes one row per calendar year and appears in every stage they were assigned, so the stage rows of the patient column sum to more than the 603,327 distinct patients of the total. Age is the median with interquartile range (IQR) in the calendar year, over the patient-years with an available birth date (all but 1,887); the female share is of patient-years with recorded sex, the English share of all patient-years. Race is tabulated on all patient-years and sums to the patient-year column within each stage; rounded shares may not sum to exactly 100. The last column counts every staged patient of 2025, the last complete calendar year, whether or not they wrote; percentages are of 596,040.

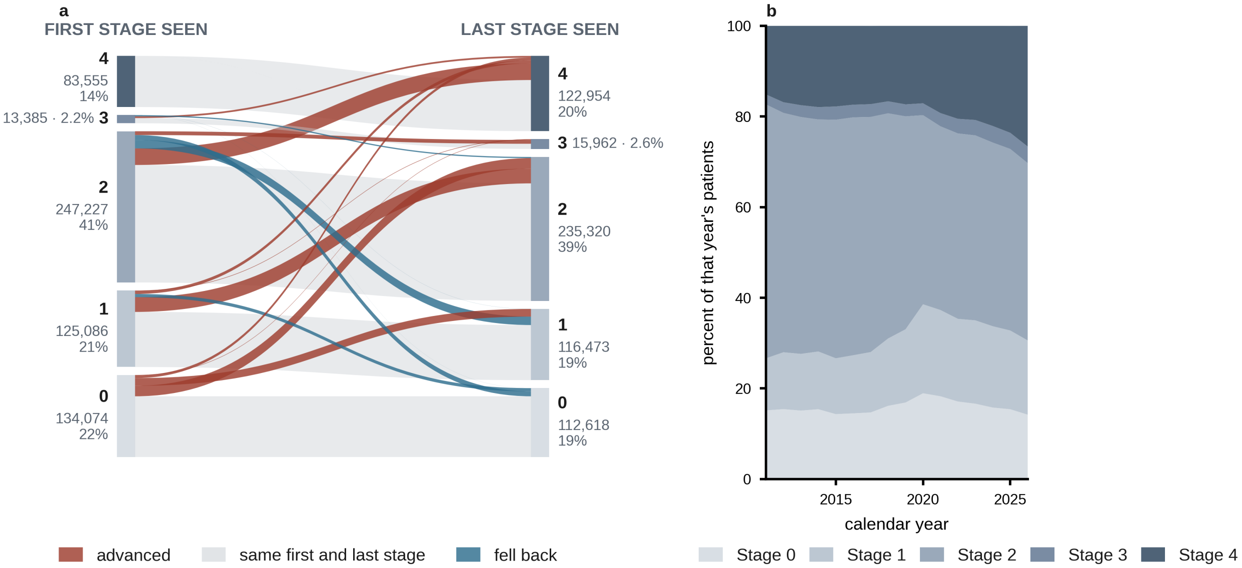


Supplementary Fig. 1: **CKM stage within patients and across calendar years.** Population: 603,327 patients across 2,035,092 staged patient-years. **a)** Each patient's first recorded stage connected to their last, where red bands lead to a higher last stage, blue bands to a lower one and gray bands to the same stage; numbers give the patients at each stage and their share. **b)** The stage composition of patients who sent at least one message in a calendar year, as a share of that year's messaging patients, shaded from light (stage 0) to dark (stage 4). CKM, cardiovascular-kidney-metabolic.

#### Supplementary Note 2: The extraction prompt, the audit and answer status

Supplementary Data 1 provides the complete extraction prompt, comprising the system prompt, the six worked examples as the twelve chat turns in which they are passed to the model, and the template that wraps each episode transcript into a user message. Of the 14,669,000 episodes sent to extraction, 99.97% parsed cleanly, 0.026% required the layered parser, and 27 failed entirely and contribute no needs. At record level, 0.33% of answer-status and 1.1% of category values fell outside their schema and were mapped onto it, with the original value retained.

In the extraction audit (Methods), the two physicians worked independently, blinded to each other and to the patient's stage, episode length, theme and need type, saw each episode's extracted needs in the order the patient raised them, received the episodes in random order, and returned only judgments, with no patient text. They judged each need on four questions and each episode on one (Supplementary Table 2), assessing only whether the extraction was faithful to the conversation, not whether the clinician's reply was good or complete. Each judgment on a need was answered yes, borderline or no, with only yes counted as correct. The second physician did not rate one episode, holding a single need, because they knew the patient.

Status was not a sampling stratum, as an episode carries several needs with different statuses, so the three statuses enter in their natural proportion. Episodes without any reply from the care team were included, since there the extraction has to recognize that no answer exists. Supplementary Table 3 gives every judgment for both physicians, as counts with Wilson intervals and weighted back to the corpus, with the agreement between them, and by stage and episode length. The weights are the shares of the 15 cells of stage and length in a random pool of 6,000 staged episodes with at least one need; rates are ratio estimators with percentile intervals from a stratified bootstrap over episodes within these cells with 2,000 replicates, and weighting moves no rate by more than about one point. The two physicians gave the same judgment for 95.3% of needs on the first question, 96.9% on the second, 96.0% on the third and 91.7% on the fourth, and for 92.0% of episodes on completeness. With about 96% of all judgments being yes, Cohen's $\kappa$ is low at this prevalence despite that agreement, between 0.16 and 0.28, and the prevalence- and bias-adjusted $\kappa$ lies between 0.84 and 0.95 (Supplementary Table 3). On the four questions, 96.0%, 97.3%, 96.0% and 92.3% of needs received a no from neither physician.

The share of needs recovered is the number of extracted needs divided by the extracted needs plus those a physician found missing, 301 of 308 for the first physician, where one episode marked as missing three or more needs was counted as three, and 300 of 315 for the second. A missed need was more frequent in episodes from which more needs had been extracted. Among episodes with one, two, three and four or more extracted needs, the first physician found a missed need in 1 of 82, 1 of 47, 0 of 21 and 2 of 13, and the second in 4 of 81, 4 of 47, 2 of 21 and 3 of 13. Neither found a missed need in any of the 55 episodes in the shortest third by transcript length in characters. Differences between stages in Supplementary Table 3 rest on few cases.

*Answer status in the corpus.* Of the 11,081,702 clustered needs that arose in episodes with at least one clinician turn, 61.7% were labeled as answered, carrying a specific response to that exact need within the episode, and yield up to 6,833,502 matched need-and-answer pairs; 12.7% carried the deferred label and 25.6% the not-answered label. In the audit sample, status labels were correct for 98.9% and 99.4% of needs labeled answered, 92.9% and 81.0% of those labeled deferred and 90.9% and 87.0% of those labeled not answered. The difference is intended, as under the prompt's rule-in design a need is labeled answered only when the transcript contains the answer, so an uncertain case falls to the lower label and the answered label stays almost free of error. The answered pairs, in which a clinician answered a real patient need instead of a vignette written for the purpose, are material on which systems that help answer patient messages could be built and evaluated. Whether they constitute training data of sufficient quality is beyond the scope of this study, since a faithfully extracted answer is not necessarily a correct or safe one, and a need without an answer in the channel may still have been addressed by phone or in a visit.

| Unit | Judgment | Question to the physician | Answers |
| --- | --- | --- | --- |
| Need | Need faithful | Was the question extracted correctly, in regards to capturing what the patient wanted to know? | yes / borderline / no |
| Need | Answer faithful | Was the reply extracted correctly, in regards to coming from the clinician's message and containing nothing the clinician did not write? | yes / borderline / no; not applicable without an answer |
| Need | Answer complete | Was the reply extracted completely, in regards to anything essential the clinician wrote in answer to this specific question? | yes / borderline / no; not applicable without an answer |
| Need | Status correct | The model labelled this question [label]. Is that correct, in regards to whether it was answered, deferred or not answered? | yes / borderline / no, with the correction |
| Episode | Episode complete | Was the conversation extracted completely, in regards to every question the patient asked? | yes / no, with the number missing: 1, 2 or 3 or more |

Supplementary Table 2: **Judgments of the extraction audit.** Four judgments for each extracted need and one for each episode, with the questions as worded on the rating sheet, where the extracted need is called the question and the extracted answer the reply. Missing needs are counted, not described, so that no patient text leaves the secure environment.

**a** Judgments across the sample, by physician

| Judgment | Denominator | Yes | Borderline | No | Correct, % (95% CI) | Weighted, % (95% CI) |
|---|---|---|---|---|---|---|
| *First physician* | | | | | | |
| Need faithful | 301 needs | 294 | 2 | 5 | 97.7 (95.3–98.9) | 97.2 (94.8–99.2) |
| Answer faithful | 224 answers | 222 | 0 | 2 | 99.1 (96.8–99.8) | 98.1 (95.3–100.0) |
| Answer complete | 224 answers | 220 | 1 | 3 | 98.2 (95.5–99.3) | 98.0 (95.1–99.9) |
| Status correct | 301 needs | 289 | 4 | 8 | 96.0 (93.2–97.7) | 95.0 (91.7–97.8) |
| Episode complete | 163 episodes | 159 | – | 4 | 97.5 (93.9–99.0) | 97.3 (94.4–99.7) |
| Needs recovered | 308 needs | 301 extracted, 7 missed | | | 97.7 (95.4–98.9) | – |
| *Second physician* | | | | | | |
| Need faithful | 300 needs | 288 | 3 | 9 | 96.0 (93.1–97.7) | 95.8 (93.0–98.1) |
| Answer faithful | 223 answers | 216 | 2 | 5 | 96.9 (93.7–98.5) | 96.6 (93.4–99.0) |
| Answer complete | 223 answers | 215 | 1 | 7 | 96.4 (93.1–98.2) | 96.3 (93.1–98.9) |
| Status correct | 300 needs | 281 | 1 | 18 | 93.7 (90.3–95.9) | 94.1 (90.8–96.9) |
| Episode complete | 162 episodes | 149 | – | 13 | 92.0 (86.8–95.3) | 92.8 (87.6–96.8) |
| Needs recovered | 315 needs | 300 extracted, 15 missed | | | 95.2 (92.3–97.1) | – |

**b** Agreement between the two physicians

| Judgment | Rated by both | Same judgment, % | $\kappa$, three answers | $\kappa$, no against not no | PABAK |
|---|---|---|---|---|---|
| Need faithful | 300 needs | 95.3 | 0.25 | 0.27 | 0.93 |
| Answer faithful | 223 answers | 96.9 | 0.21 | 0.28 | 0.95 |
| Answer complete | 223 answers | 96.0 | 0.23 | 0.18 | 0.94 |
| Status correct | 300 needs | 91.7 | 0.16 | 0.20 | 0.88 |
| Episode complete | 162 episodes | 92.0 | – | 0.21 | 0.84 |

**c** Status label assigned by the extraction against the status judged correct

| | Judged correct | | | | |
|---|---|---|---|---|---|
| Label assigned | Answered | Deferred | Not answered | Borderline, no correction | Total |
| *First physician* | | | | | |
| Answered | 180 | 0 | 1 | 1 | 182 |
| Deferred | 1 | 39 | 2 | 0 | 42 |
| Not answered | 2 | 2 | 70 | 3 | 77 |
| *Second physician* | | | | | |
| Answered | 180 | 0 | 1 | 0 | 181 |
| Deferred | 8 | 34 | 0 | 0 | 42 |
| Not answered | 1 | 8 | 67 | 1 | 77 |

Supplementary Table 3: **Results of the extraction audit.** Continued on the next page.

**d** Share judged correct by stage and episode length, %

| Stratum | Episodes | Needs | Need faithful | Answer faithful | Answer complete | Status correct | Episode complete |
| --- | --- | --- | --- | --- | --- | --- | --- |
| *First physician* | | | | | | | |
| Stage 0 | 33 | 60 | 93.3 | 100.0 | 100.0 | 98.3 | 97.0 |
| Stage 1 | 33 | 58 | 100.0 | 100.0 | 100.0 | 96.6 | 97.0 |
| Stage 2 | 33 | 61 | 95.1 | 95.5 | 95.5 | 93.4 | 100.0 |
| Stage 3 | 32 | 55 | 100.0 | 100.0 | 94.9 | 96.4 | 100.0 |
| Stage 4 | 32 | 67 | 100.0 | 100.0 | 100.0 | 95.5 | 93.8 |
| Short episode | 55 | 65 | 98.5 | 97.5 | 97.5 | 93.8 | 100.0 |
| Typical episode | 55 | 98 | 95.9 | 100.0 | 100.0 | 95.9 | 98.2 |
| Long episode | 53 | 138 | 98.6 | 99.1 | 97.4 | 97.1 | 94.3 |
| *Second physician* | | | | | | | |
| Stage 0 | 33 | 60 | 91.5 | 97.8 | 95.7 | 94.9 | 87.5 |
| Stage 1 | 33 | 58 | 98.3 | 95.3 | 95.3 | 86.2 | 90.9 |
| Stage 2 | 33 | 61 | 95.1 | 95.5 | 95.5 | 93.4 | 93.9 |
| Stage 3 | 32 | 55 | 98.2 | 97.4 | 97.4 | 96.4 | 93.8 |
| Stage 4 | 32 | 67 | 97.0 | 98.0 | 98.0 | 97.0 | 93.8 |
| Short episode | 55 | 65 | 100.0 | 97.5 | 95.0 | 90.8 | 100.0 |
| Typical episode | 55 | 98 | 95.9 | 97.1 | 98.6 | 94.9 | 90.9 |
| Long episode | 53 | 138 | 94.2 | 96.5 | 95.6 | 94.2 | 84.6 |

Supplementary Table 3: **Results of the extraction audit (continued).** **a)** Every judgment across the sample, for each physician. **b)** Agreement between the two physicians on the needs and episodes both rated. **c)** The status label assigned by the extraction (rows) against the status judged correct in the audit (columns); a borderline judgment carries no corrected status. **d)** Share judged correct by stage and episode length. Each judgment on a need was answered yes, borderline or no; only yes counts as correct. The second physician rated 162 episodes and 300 needs, as one episode holding a single need was not rated (the physician knew the patient); episode and need counts in d refer to the drawn sample. Answer judgments apply to needs with an extracted answer. Intervals for counts are Wilson score intervals (CI); weighted rates are ratio estimators weighted to the shares of the 15 cells of stage and length in a random pool of 6,000 staged episodes, with intervals from a stratified bootstrap over episodes (2,000 replicates). Needs recovered is the share of extracted needs among all needs the physician identified, extracted or missed; for the first physician one episode marked as missing three or more needs is counted as three. Cohen's $\kappa$ is given over the three answers and for no against not no; PABAK is the prevalence- and bias-adjusted $\kappa$. Episode length is the length of the transcript in characters, in thirds. A dash marks cells that do not apply.

### Supplementary Note 3: Cluster names, families, CKM relevance and clustering by stage

*Signals for cluster names and families.* Families cannot be inferred from the geometry of the map. The diet-and-nutrition and continuous positive airway pressure (CPAP)-equipment clusters belong to the same self-management family, as adiposity and sleep apnea occur in the same patients and weight loss is first-line in sleep apnea care, yet only 7.0% of all cluster pairs are farther apart than these two. Names and families therefore arise from three signals, laid out side by side in one evidence document per cluster, with the decision made manually after reading all three (Supplementary Data 2, which also gives the reason for each family and withholds the example needs as patient text).

The first signal is the category mix, the distribution of the nine extracted *need type* categories across a cluster's needs, assigned during extraction without access to cluster membership and therefore from outside the embedding space. A cluster whose top category holds less than 60% of its needs is clinically defined, otherwise function-defined; 61 of the 115 are clinically defined, with top-category shares running from 21.1 to 98.6%. In 76 of the 115 clusters the assigned family followed the dominant category, and in 39, of which 34 were clinically defined, it deliberately departed from it in favor of the other two signals, in both cases after review. For the cluster name, this signal informs but does not decide.

The second signal is a keyword signature. The vocabulary is built once across all 18,009,341 unique needs as single words, so that repeated identical formulations cannot dominate a signature. After removal of scikit-learn's 318-term English stop-word list [2], version 1.9.0, a term must occur in at least 50 distinct texts, and the 20,000 most frequent survivors are kept. Every term in every cluster is then scored by its smoothed log ratio against the corpus baseline, adapted from [3], weighted by its within-cluster frequency [4], as

$$\text{score}(t) \;=\; \left[\log \frac{c_{\text{cluster}}(t)+1}{N_{\text{cluster}}+V} \;-\; \log \frac{c_{\text{corpus}}(t)+1}{N_{\text{corpus}}+V}\right] \;\times\; \log\bigl(2+c_{\text{cluster}}(t)\bigr),$$

where $c$ is the number of occurrences of term $t$ across the distinct texts, each text counted once, $N$ is the sum of these counts over the vocabulary and $V$ the vocabulary size of 20,000. The first factor measures what is more frequent in this cluster than elsewhere, not what is frequent overall; adding one to every count prevents an undefined logarithm, and the logarithmic damping keeps the common words from returning, as they would under a linear weight. The top eight terms by this score form the cluster's signature.

The third signal is direct, twelve randomly drawn canonical needs per cluster, which give an unmediated reading of the cluster's content.

*Clusters and CKM relevance.* Supplementary Table 4 lists every cluster of the map by family, with its size and its share at each stage. Supplementary Table 5 lists the themes classified as core or possible, and the cardiovascular-kidney-metabolic (CKM) share of clustered needs under each reading. Where a theme could reasonably be assigned to the adjacent class, that alternative is recorded, and the share is also reported with every alternative applied that lowers relevance and with every one that raises it. The 95% interval of the share across all needs is a Wilson score interval for the sample of 400 needs outside any cluster and reflects sampling uncertainty only.

| | | | | | | | Share of each stage’s clustered needs (%) | | | | |
|---|---|---|---|---|---|---|---|---|---|---|---|
| No. | Theme | Defined | CKM relevance | Alternative | Needs | All (%) | Stage 0 | Stage 1 | Stage 2 | Stage 3 | Stage 4 |
| **Symptoms and conditions** (25 themes, 2,740,912 needs, 22.2%) | | | | | | | | | | | |
| 43 | Upper respiratory and ENT | clinical | none | | 278,861 | 2.26 | 2.26 | 2.31 | 2.38 | 1.98 | 2.09 |
| 38 | Gastrointestinal | clinical | none | | 264,013 | 2.14 | 2.68 | 2.25 | 2.12 | 1.97 | 1.92 |
| 29 | Urinary tract | clinical | possible | none | 253,944 | 2.06 | 1.86 | 1.83 | 2.03 | 2.85 | 2.16 |
| 8 | Ophthalmology | clinical | none | possible | 204,916 | 1.66 | 1.72 | 1.53 | 1.59 | 1.74 | 1.80 |
| 4 | Thyroid | clinical | none | possible | 184,561 | 1.50 | 1.92 | 2.07 | 1.56 | 1.10 | 1.04 |
| 54 | Cardiac symptoms and cardiology referral | clinical | core | | 156,259 | 1.27 | 0.59 | 0.60 | 0.75 | 0.80 | 2.68 |
| 73 | Foot and podiatry | clinical | none | possible | 126,632 | 1.03 | 1.00 | 1.05 | 1.02 | 0.98 | 1.05 |
| 32 | Ear, hearing and audiology | clinical | none | | 123,099 | 1.00 | 0.99 | 0.94 | 1.01 | 0.91 | 1.02 |
| 76 | Knee, hip and orthopedics | clinical | none | | 113,946 | 0.92 | 0.85 | 0.97 | 0.92 | 0.79 | 0.95 |
| 80 | Dermatology | clinical | none | | 109,745 | 0.89 | 1.15 | 1.00 | 0.92 | 0.75 | 0.70 |
| 82 | Mental health and psychiatry | clinical | none | | 108,036 | 0.88 | 1.11 | 1.02 | 0.94 | 0.62 | 0.65 |
| 22 | Liver, gallbladder and pancreas | clinical | possible | | 96,220 | 0.78 | 0.71 | 0.75 | 0.82 | 0.81 | 0.75 |
| 75 | Numbness, tingling and hand symptoms | clinical | none | | 94,704 | 0.77 | 0.84 | 0.84 | 0.79 | 0.61 | 0.69 |
| 28 | Kidney disease and stones | clinical | core | possible | 69,424 | 0.56 | 0.24 | 0.24 | 0.46 | 1.88 | 0.79 |
| 41 | Neurology and cognitive concerns | clinical | none | possible | 67,964 | 0.55 | 0.49 | 0.42 | 0.47 | 0.45 | 0.76 |
| 52 | Migraine and headache | clinical | none | | 65,681 | 0.53 | 0.65 | 0.61 | 0.59 | 0.27 | 0.40 |
| 56 | Dental and oral | clinical | none | | 61,608 | 0.50 | 0.46 | 0.38 | 0.48 | 0.52 | 0.59 |
| 78 | Rash and itching | clinical | none | | 60,124 | 0.49 | 0.58 | 0.58 | 0.50 | 0.45 | 0.39 |
| 83 | Sleep, fatigue and insomnia | clinical | none | possible | 59,711 | 0.48 | 0.49 | 0.43 | 0.51 | 0.44 | 0.46 |
| 44 | Allergy and antihistamines | clinical | none | | 55,118 | 0.45 | 0.65 | 0.56 | 0.47 | 0.31 | 0.29 |
| 70 | Hair and scalp | clinical | none | | 40,672 | 0.33 | 0.47 | 0.38 | 0.34 | 0.27 | 0.24 |
| 74 | Shoulder and rotator cuff | clinical | none | | 37,369 | 0.30 | 0.30 | 0.33 | 0.30 | 0.23 | 0.30 |
| 9 | Endocrinology and adrenal | clinical | none | possible | 36,679 | 0.30 | 0.31 | 0.28 | 0.32 | 0.29 | 0.26 |
| 5 | Cysts and lumps | clinical | none | | 36,016 | 0.29 | 0.43 | 0.37 | 0.31 | 0.19 | 0.19 |
| 53 | Dizziness and vertigo | function | possible | | 35,610 | 0.29 | 0.23 | 0.23 | 0.28 | 0.27 | 0.36 |
| **Access to care** (12 themes, 1,816,834 needs, 14.7%) | | | | | | | | | | | |
| 99 | Appointment scheduling and availability | function | none | | 564,044 | 4.57 | 4.91 | 4.86 | 4.55 | 4.10 | 4.42 |
| 87 | Video visits and telehealth | function | none | | 263,576 | 2.14 | 2.00 | 1.93 | 1.94 | 2.22 | 2.58 |
| 100 | Provider assignment and referral | clinical | none | | 171,378 | 1.39 | 1.36 | 1.32 | 1.32 | 1.35 | 1.54 |
| 102 | Surgery scheduling | clinical | none | | 145,013 | 1.18 | 1.27 | 1.34 | 1.23 | 0.91 | 1.03 |
| 98 | Appointment rescheduling | function | none | | 144,508 | 1.17 | 1.16 | 1.24 | 1.16 | 1.15 | 1.16 |
| 68 | Physical therapy and rehabilitation | clinical | none | | 137,591 | 1.12 | 1.34 | 1.35 | 1.08 | 0.76 | 1.04 |
| 107 | Visits, sessions and classes | function | none | | 91,989 | 0.75 | 0.86 | 0.79 | 0.75 | 0.67 | 0.69 |
| 104 | Named-clinician referrals | clinical | none | | 89,616 | 0.73 | 0.78 | 0.75 | 0.73 | 0.64 | 0.70 |
| 94 | Appointment cancellation and waitlists | function | none | | 82,780 | 0.67 | 0.70 | 0.68 | 0.65 | 0.60 | 0.69 |
| 103 | Procedure scheduling | clinical | none | | 52,831 | 0.43 | 0.43 | 0.43 | 0.40 | 0.30 | 0.49 |
| 91 | Named-clinician scheduling | function | none | | 37,448 | 0.30 | 0.28 | 0.24 | 0.28 | 0.30 | 0.37 |
| 97 | Care transfer and health-system access | clinical | none | | 36,060 | 0.29 | 0.27 | 0.25 | 0.27 | 0.32 | 0.35 |
| **Diagnostics, laboratory** (13 themes, 1,687,982 needs, 13.7%) | | | | | | | | | | | |
| 40 | Blood draw and phlebotomy logistics | function | none | possible | 353,918 | 2.87 | 2.72 | 2.79 | 2.83 | 3.40 | 2.94 |
| 89 | Laboratory orders and standing orders | function | none | possible | 262,017 | 2.12 | 1.96 | 1.98 | 2.09 | 3.36 | 2.13 |
| 88 | Test results and their release | function | possible | | 243,115 | 1.97 | 2.20 | 2.18 | 1.95 | 2.25 | 1.79 |
| 21 | Lipids and metabolic panel | function | core | | 193,635 | 1.57 | 0.93 | 1.30 | 1.61 | 1.73 | 1.86 |
| 85 | Sleep studies and apnea | clinical | none | possible | 117,914 | 0.96 | 0.84 | 1.15 | 0.98 | 0.68 | 0.93 |
| 19 | Blood counts and hematology | function | none | | 79,424 | 0.64 | 0.69 | 0.59 | 0.60 | 0.83 | 0.69 |
| 57 | Biopsy and pathology | function | none | | 78,450 | 0.64 | 0.72 | 0.64 | 0.67 | 0.69 | 0.53 |

*Continued on the next page*

| | | | | | | | Share of each stage’s clustered needs (%) | | | | |
|---|---|---|---|---|---|---|---|---|---|---|---|
| No. | Theme | Defined | CKM relevance | Alternative | Needs | All (%) | Stage 0 | Stage 1 | Stage 2 | Stage 3 | Stage 4 |
| 18 | Iron and anemia | clinical | none | possible | 71,463 | 0.58 | 0.78 | 0.72 | 0.51 | 0.63 | 0.54 |
| 34 | Vitamin D and calcium | clinical | none | | 69,985 | 0.57 | 0.74 | 0.75 | 0.59 | 0.50 | 0.40 |
| 24 | Genetic testing | clinical | none | | 67,457 | 0.55 | 0.93 | 1.07 | 0.47 | 0.35 | 0.32 |
| 11 | Fasting instructions for tests | function | possible | | 64,340 | 0.52 | 0.47 | 0.48 | 0.52 | 0.62 | 0.54 |
| 81 | External laboratory routing | function | none | | 44,301 | 0.36 | 0.39 | 0.37 | 0.36 | 0.50 | 0.33 |
| 30 | Calcium, magnesium and coronary calcium | clinical | possible | none | 41,963 | 0.34 | 0.30 | 0.26 | 0.31 | 0.41 | 0.43 |
| **Medication therapy** (14 themes, 1,036,249 needs, 8.4%) | | | | | | | | | | | |
| 27 | Antibiotics | function | none | | 146,644 | 1.19 | 1.19 | 1.02 | 1.17 | 1.22 | 1.29 |
| 51 | Pain management | clinical | none | | 116,159 | 0.94 | 0.73 | 0.83 | 1.04 | 0.79 | 0.94 |
| 47 | Antihypertensives | function | core | | 83,893 | 0.68 | 0.03 | 0.03 | 0.56 | 1.08 | 1.35 |
| 1 | Corticosteroids | function | none | | 73,789 | 0.60 | 0.52 | 0.44 | 0.59 | 0.87 | 0.66 |
| 17 | Anticoagulation | function | core | possible | 71,584 | 0.58 | 0.14 | 0.17 | 0.22 | 0.30 | 1.54 |
| 2 | Gabapentin and neuropathic agents | function | none | possible | 69,595 | 0.56 | 0.48 | 0.40 | 0.60 | 0.55 | 0.61 |
| 77 | Opioid analgesics | function | none | | 65,924 | 0.53 | 0.24 | 0.30 | 0.60 | 0.63 | 0.63 |
| 45 | Inhalers and asthma | function | none | | 65,184 | 0.53 | 0.46 | 0.54 | 0.56 | 0.47 | 0.52 |
| 20 | Statins | function | core | | 65,107 | 0.53 | 0.16 | 0.24 | 0.45 | 0.58 | 0.91 |
| 26 | Psychotropics and antiemetics | function | none | | 61,111 | 0.50 | 0.58 | 0.49 | 0.53 | 0.43 | 0.41 |
| 15 | GLP-1: Ozempic, Mounjaro and Wegovy (read with cluster 14 as one theme) | function | core | | 50,988 | 0.41 | 0.01 | 0.08 | 0.56 | 0.76 | 0.44 |
| 14 | GLP-1: Zepbound and semaglutide (read with cluster 15 as one theme) | function | core | | 44,499 | 0.36 | 0.04 | 0.27 | 0.48 | 0.34 | 0.35 |
| 69 | Over-the-counter analgesics | function | none | | 44,190 | 0.36 | 0.32 | 0.36 | 0.37 | 0.33 | 0.35 |
| 25 | Proton pump inhibitors and sedatives | function | none | | 40,861 | 0.33 | 0.29 | 0.27 | 0.34 | 0.36 | 0.36 |
| 48 | Testosterone | clinical | none | | 36,721 | 0.30 | 0.25 | 0.29 | 0.34 | 0.28 | 0.26 |
| **Diagnostics, imaging** (8 themes, 830,143 needs, 6.7%) | | | | | | | | | | | |
| 72 | MRI and cross-sectional imaging | clinical | none | | 244,365 | 1.98 | 2.45 | 2.31 | 1.94 | 1.36 | 1.81 |
| 71 | CT and radiology scans | function | none | | 131,624 | 1.07 | 0.88 | 0.90 | 1.05 | 1.01 | 1.24 |
| 62 | X-ray | function | none | | 104,339 | 0.85 | 0.85 | 0.89 | 0.87 | 0.65 | 0.82 |
| 60 | Ultrasound | function | none | | 102,000 | 0.83 | 1.28 | 1.32 | 0.80 | 0.53 | 0.52 |
| 50 | Echocardiography and aorta | clinical | core | | 92,486 | 0.75 | 0.31 | 0.28 | 0.43 | 0.59 | 1.64 |
| 49 | PET and nuclear imaging | function | none | possible | 60,252 | 0.49 | 0.31 | 0.29 | 0.51 | 0.81 | 0.57 |
| 55 | ECG and cardiac tracing | function | core | | 47,767 | 0.39 | 0.21 | 0.21 | 0.29 | 0.34 | 0.68 |
| 66 | Musculoskeletal MRI | function | none | | 47,310 | 0.38 | 0.46 | 0.45 | 0.39 | 0.25 | 0.33 |
| **Administration and coverage** (10 themes, 768,728 needs, 6.2%) | | | | | | | | | | | |
| 106 | Phone contact and messaging | function | none | | 140,432 | 1.14 | 1.08 | 1.10 | 1.10 | 1.13 | 1.24 |
| 105 | Disability forms and work certification | function | none | | 111,594 | 0.90 | 1.00 | 1.24 | 0.97 | 0.68 | 0.66 |
| 113 | Work notes and medical records | function | none | | 86,790 | 0.70 | 0.73 | 0.99 | 0.79 | 0.46 | 0.47 |
| 112 | Insurance coverage and billing | function | none | | 81,077 | 0.66 | 0.81 | 0.78 | 0.68 | 0.53 | 0.52 |
| 96 | Prior authorization and drug cost | clinical | possible | none | 75,257 | 0.61 | 0.57 | 0.53 | 0.67 | 0.62 | 0.56 |
| 109 | Disability claims | function | none | | 71,457 | 0.58 | 0.54 | 0.84 | 0.66 | 0.40 | 0.39 |
| 108 | Medical records access and transfer | function | none | | 57,671 | 0.47 | 0.57 | 0.52 | 0.44 | 0.40 | 0.45 |
| 114 | Forms and attachments | function | none | | 56,870 | 0.46 | 0.52 | 0.66 | 0.47 | 0.37 | 0.36 |
| 111 | Billing codes and charges | function | none | | 46,669 | 0.38 | 0.58 | 0.54 | 0.38 | 0.21 | 0.24 |
| 110 | Letters and accommodations | function | none | | 40,911 | 0.33 | 0.35 | 0.38 | 0.35 | 0.30 | 0.28 |

*Continued on the next page*

| | | | | | | | Share of each stage's clustered needs (%) | | | | |
|---|---|---|---|---|---|---|---|---|---|---|---|
| No. | Theme | Defined | CKM relevance | Alternative | Needs | All (%) | Stage 0 | Stage 1 | Stage 2 | Stage 3 | Stage 4 |
| **Monitoring, devices and self-management** (7 themes, 760,304 needs, 6.2%) | | | | | | | | | | | |
| 42 | Glucose monitoring and diabetes supplies | clinical | core | | 255,056 | 2.07 | 0.65 | 1.17 | 2.38 | 3.82 | 2.29 |
| 31 | Blood-pressure monitoring | clinical | core | | 183,322 | 1.49 | 0.22 | 0.25 | 1.56 | 2.42 | 2.26 |
| 35 | Diet and nutrition | clinical | possible | | 84,286 | 0.68 | 0.62 | 0.67 | 0.71 | 0.85 | 0.65 |
| 86 | CPAP equipment and supplies | clinical | none | possible | 77,542 | 0.63 | 0.36 | 0.65 | 0.64 | 0.55 | 0.73 |
| 33 | Vitamins and supplements | clinical | none | | 58,103 | 0.47 | 0.50 | 0.46 | 0.47 | 0.52 | 0.46 |
| 36 | Weight and weight management | clinical | core | | 53,071 | 0.43 | 0.11 | 0.36 | 0.56 | 0.55 | 0.37 |
| 67 | Exercise and activity restrictions | function | none | | 48,924 | 0.40 | 0.51 | 0.48 | 0.36 | 0.26 | 0.39 |
| **Screening and prevention** (8 themes, 733,961 needs, 5.9%) | | | | | | | | | | | |
| 12 | Vaccination | function | none | | 304,112 | 2.47 | 2.42 | 2.51 | 2.44 | 3.01 | 2.43 |
| 61 | Mammography and breast imaging | clinical | none | | 116,022 | 0.94 | 1.39 | 1.27 | 1.05 | 0.60 | 0.51 |
| 16 | Bone density and osteoporosis | clinical | none | | 80,210 | 0.65 | 0.80 | 0.56 | 0.67 | 0.64 | 0.60 |
| 13 | Immunity titers and travel vaccines | clinical | none | | 62,382 | 0.51 | 0.79 | 0.78 | 0.51 | 0.37 | 0.29 |
| 6 | Shingles vaccination | clinical | none | | 51,907 | 0.42 | 0.39 | 0.43 | 0.47 | 0.43 | 0.36 |
| 84 | Annual physical and wellness visits | function | none | | 44,876 | 0.36 | 0.43 | 0.48 | 0.38 | 0.32 | 0.27 |
| 0 | PSA and prostate screening | function | none | | 37,723 | 0.31 | 0.15 | 0.23 | 0.32 | 0.43 | 0.36 |
| 3 | Tuberculosis testing and clearance | clinical | none | | 36,729 | 0.30 | 0.53 | 0.53 | 0.29 | 0.17 | 0.14 |
| **Medication supply** (4 themes, 674,355 needs, 5.5%) | | | | | | | | | | | |
| 95 | Medication and pharmacy | function | possible | | 370,238 | 3.00 | 2.89 | 2.62 | 3.12 | 3.25 | 2.98 |
| 93 | Prescription refills | function | possible | | 194,528 | 1.58 | 1.26 | 1.26 | 1.77 | 1.57 | 1.53 |
| 92 | Pharmacy routing | function | possible | none | 61,657 | 0.50 | 0.48 | 0.41 | 0.52 | 0.55 | 0.50 |
| 90 | Prescription renewal | function | possible | | 47,932 | 0.39 | 0.30 | 0.27 | 0.35 | 0.49 | 0.51 |
| **Procedures and interventions** (5 themes, 525,599 needs, 4.3%) | | | | | | | | | | | |
| 37 | Colonoscopy and endoscopy | clinical | none | | 179,757 | 1.46 | 1.70 | 1.62 | 1.49 | 1.26 | 1.27 |
| 46 | Injections and infusions | clinical | none | | 110,734 | 0.90 | 0.83 | 0.78 | 0.92 | 0.99 | 0.93 |
| 39 | Infusions and transfusions | clinical | none | | 95,143 | 0.77 | 0.86 | 0.61 | 0.72 | 1.25 | 0.80 |
| 79 | Wound care and incisions | clinical | none | | 92,963 | 0.75 | 0.77 | 0.76 | 0.75 | 0.58 | 0.77 |
| 59 | Breast surgery and implants | clinical | none | | 47,002 | 0.38 | 0.57 | 0.52 | 0.43 | 0.21 | 0.20 |
| **Reproductive and sexual health** (5 themes, 331,262 needs, 2.7%) | | | | | | | | | | | |
| 23 | Fertility, pregnancy and gynecology | clinical | none | | 105,209 | 0.85 | 1.90 | 2.07 | 0.74 | 0.26 | 0.18 |
| 64 | Hormones and menopause | clinical | none | | 75,450 | 0.61 | 1.09 | 0.86 | 0.66 | 0.27 | 0.29 |
| 63 | Vaginal bleeding and menstrual | function | none | | 61,479 | 0.50 | 0.96 | 1.00 | 0.48 | 0.17 | 0.17 |
| 65 | Contraception | function | none | | 49,978 | 0.41 | 1.23 | 0.81 | 0.35 | 0.06 | 0.03 |
| 7 | Sexually transmitted infections | function | none | | 39,146 | 0.32 | 0.64 | 0.55 | 0.34 | 0.09 | 0.09 |
| **Treatment planning and urgent concerns** (2 themes, 215,228 needs, 1.7%) | | | | | | | | | | | |
| 101 | Symptom course and urgent concerns | clinical | possible | | 116,173 | 0.94 | 1.08 | 0.93 | 0.96 | 0.89 | 0.87 |
| 58 | Oncology treatment | clinical | none | | 99,055 | 0.80 | 0.67 | 0.57 | 0.88 | 1.10 | 0.78 |
| **COVID-19** (1 theme, 214,119 needs, 1.7%) | | | | | | | | | | | |

| | | | | | | | | | | |
|---|---|---|---|---|---|---|---|---|---|---|
| 10 | COVID-19 testing and protocols | clinical | none | | 214,119 | 1.74 | 1.94 | 2.12 | 1.73 | 1.69 | 1.51 |

Supplementary Table 4: **Clusters by family.** Every cluster of the map with its family, whether it is clinically defined or function-defined (Supplementary Note 3), its CKM relevance, needs, share of all clustered needs, and share of each stage's clustered needs, all shares in percent. CKM relevance is the assigned class, core when the theme concerns a condition of the CKM definition or its drugs, measurements or examinations, possible when it could concern CKM without being confined to it, and none otherwise; the needs about CKM reported in the main text are the core themes. Alternative gives the adjacent class where a theme could reasonably be assigned to it; the minimum reading applies every alternative that lowers relevance, the maximum reading every alternative that raises it (Supplementary Table 5).

*Clustering each stage on its own.* As a second cross-sectional view, each stage was clustered independently on 487,142 distinct needs from among those clustered in the joint map, the size of the smallest stage, with the minimum cluster size scaled proportionally to 920 and every other parameter held as in the main analysis (Methods). All five maps draw their vectors from the same embedding matrix, the precondition for applying one stage's map to another stage's needs. The five stages sustain 135, 133, 152, 144 and 145 clusters and leave 6.8 to 9.7% of the 487,142 distinct needs they were fitted on as noise. The cluster counts differ by up to nineteen, so the clusters of one stage cannot be mapped one to one onto those of another, nor are the maps interchangeable. Another stage's map leaves 10.6 to 16.8% of a stage's needs unplaced, so the lowest transfer figure lies above the highest own one. All comparisons across stages in the main text therefore use the one joint map.

**a** Themes classified as core or possible

| Theme | Family | Needs | Stage 0 (%) | Stage 4 (%) |
| --- | --- | ---: | ---: | ---: |
| **CKM relevance: core** | | | | |
| Glucose monitoring and diabetes supplies | Monitoring, devices and self-management | 255,056 | 0.65 | 2.29 |
| Lipids and metabolic panel | Diagnostics, laboratory | 193,635 | 0.93 | 1.86 |
| Blood-pressure monitoring | Monitoring, devices and self-management | 183,322 | 0.22 | 2.26 |
| Cardiac symptoms and cardiology referral | Symptoms and conditions | 156,259 | 0.59 | 2.68 |
| GLP-1 receptor agonists | Medication therapy | 95,487 | 0.05 | 0.79 |
| Echocardiography and aorta | Diagnostics, imaging | 92,486 | 0.31 | 1.64 |
| Antihypertensives | Medication therapy | 83,893 | 0.03 | 1.35 |
| Anticoagulation | Medication therapy | 71,584 | 0.14 | 1.54 |
| Kidney disease and stones | Symptoms and conditions | 69,424 | 0.24 | 0.79 |
| Statins | Medication therapy | 65,107 | 0.16 | 0.91 |
| Weight and weight management | Monitoring, devices and self-management | 53,071 | 0.11 | 0.37 |
| ECG and cardiac tracing | Diagnostics, imaging | 47,767 | 0.21 | 0.68 |
| **CKM relevance: possible** | | | | |
| Medication and pharmacy | Medication supply | 370,238 | 2.89 | 2.98 |
| Urinary tract | Symptoms and conditions | 253,944 | 1.86 | 2.16 |
| Test results and their release | Diagnostics, laboratory | 243,115 | 2.20 | 1.79 |
| Prescription refills | Medication supply | 194,528 | 1.26 | 1.53 |
| Symptom course and urgent concerns | Treatment planning and urgent concerns | 116,173 | 1.08 | 0.87 |
| Liver, gallbladder and pancreas | Symptoms and conditions | 96,220 | 0.71 | 0.75 |
| Diet and nutrition | Monitoring, devices and self-management | 84,286 | 0.62 | 0.65 |
| Prior authorization and drug cost | Administration and coverage | 75,257 | 0.57 | 0.56 |
| Fasting instructions for tests | Diagnostics, laboratory | 64,340 | 0.47 | 0.54 |
| Pharmacy routing | Medication supply | 61,657 | 0.48 | 0.50 |
| Prescription renewal | Medication supply | 47,932 | 0.30 | 0.51 |
| Calcium, magnesium and coronary calcium | Diagnostics, laboratory | 41,963 | 0.30 | 0.43 |
| Dizziness and vertigo | Symptoms and conditions | 35,610 | 0.23 | 0.36 |

**b** CKM share of clustered needs under each reading, %

| Reading | Stage 0 | Stage 1 | Stage 2 | Stage 3 | Stage 4 | All |
| --- | ---: | ---: | ---: | ---: | ---: | ---: |
| core, as assigned | 3.64 | 5.21 | 10.31 | 15.19 | 17.16 | 11.08 |
| core + possible, as assigned | 16.62 | 17.63 | 24.34 | 30.62 | 30.78 | 24.74 |
| core, minimum | 3.26 | 4.79 | 9.63 | 13.01 | 14.83 | 9.94 |
| core + possible, minimum | 13.41 | 14.60 | 20.80 | 26.18 | 27.13 | 21.24 |
| core + possible, maximum | 30.00 | 31.40 | 37.96 | 45.60 | 44.61 | 38.47 |

Supplementary Table 5: **CKM relevance.** **a)** Themes classified as core or possible, with their family, size and share of clustered needs at stages 0 and 4. **b)** The CKM share of clustered needs at each stage, counting core themes alone or core and possible themes together, under the assigned classes and under the minimum and maximum readings of the alternatives (Supplementary Table 4). The needs about CKM reported in the main text are core, as assigned. No alternative moves a theme into core, so core has no maximum reading.

### Supplementary Note 4: Cross-sectional profiles

*Distances along the disease axis.* The total variation distance between stage profiles follows the disease axis, 10.3 percentage points between adjacent stages against 19.8 and 19.7 between stages three and four apart, as medians over the stage pairs.

*Standardized profiles and clinical contact.* Supplementary Table 6 recomputes the profiles at a common distribution of age, of sex, of both, of clinical contacts per patient-year and of calendar years, and Supplementary Table 7 gives clinical contacts and measurement days per patient-year by stage. Clinical contacts count encounters in which the patient was seen, in person or remotely, and exclude messages, calls and refill requests. Restricted to the 143,494 patients whose clustered needs fall in two or more stages, the distance between stages 0 and 4 is 17.7 percentage points against 19.7 in the whole cohort (Supplementary Table 6).

| | As reported | Age | Sex | Age and sex | Clinical contact | Calendar year | Two or more stages |
|---|---|---|---|---|---|---|---|
| **Profiles, stage 0 against stage 4** | | | | | | | |
| Distance, per need (pp) | 19.7 | 17.4 | 18.2 | 16.4 | 21.4 | 19.7 | 17.7 |
| Distance, per patient-year (pp) | 21.7 | 19.8 | 20.1 | 18.5 | 23.5 | 21.6 | 19.2 |
| Spearman rank correlation | 0.48 | 0.58 | 0.53 | 0.61 | 0.49 | 0.48 | 0.54 |
| Themes moving materially (of 114) | 67 | 56 | 69 | 60 | 70 | 69 | 64 |
| Themes rising $> 0.5$ pp | 11 | 11 | 10 | 9 | 13 | 10 | – |
| Themes falling $> 0.5$ pp | 11 | 10 | 13 | 9 | 13 | 12 | – |
| **Volume, clustered needs per patient-year** | | | | | | | |
| Stage 0 | 4.41 | 4.51 | 4.29 | 4.38 | 5.52 | 4.39 | – |
| Stage 1 | 4.38 | 4.43 | 4.33 | 4.39 | 5.33 | 4.36 | – |
| Stage 2 | 6.12 | 6.11 | 6.12 | 6.13 | 6.12 | 6.17 | – |
| Stage 3 | 7.90 | 8.57 | 8.11 | 8.77 | 6.60 | 7.94 | – |
| Stage 4 | 8.22 | 8.33 | 8.49 | 8.65 | 6.38 | 8.30 | – |
| Ratio, stage 4 to stage 0 | 1.86 | 1.85 | 1.98 | 1.97 | 1.16 | 1.89 | – |
| **Standard population** | | | | | | | |
| Strata supported | 1 of 1 | 5 of 5 | 2 of 2 | 10 of 10 | 5 of 5 | 12 of 18 | – |
| Standard excluded, % | 0.00 | 0.00 | 0.00 | 0.00 | 0.00 | 3.43 | – |

Supplementary Table 6: **Cross-sectional profiles, as reported and standardized.** Profiles over the 114 themes, recomputed by direct standardization to the distribution of all panel patient-years, by age in five bands (under 40, 40s, 50s, 60s, 70 and over), by sex, by both, and by clinical contacts per patient-year in quintiles, so that the cut points follow the data. The calendar-year column standardizes to the distribution of calendar years across all panel patient-years. The last column is not standardized and restricts the profiles to the 143,494 patients whose clustered needs fall in two or more stages. Distances and rank correlations are computed per need; the per-patient-year distance averages each patient-year's shares. A theme moves materially when its share changes by more than half a percentage point or by a factor of more than 1.25 in either direction. A stratum or calendar year enters the standard only when it holds at least 1,000 patient-years at every stage; the last two rows give the strata that met this and the share of the standard population left out. A dash marks values that were not computed. pp, percentage points.

| Stage | Patient-years | Clinical contacts, median (IQR) | Clinical contacts, mean | Measurement days, median (IQR) | Measurement days, mean | Without clinical contact, % |
|---|---|---|---|---|---|---|
| Stage 0 | 324,436 | 4 (2–8) | 6.28 | 3 (1–6) | 4.48 | 7.1 |
| Stage 1 | 330,972 | 4 (2–8) | 6.50 | 3 (1–6) | 4.82 | 6.5 |
| Stage 2 | 888,995 | 6 (3–12) | 9.85 | 5 (2–9) | 7.06 | 4.1 |
| Stage 3 | 64,365 | 8 (4–18) | 14.58 | 8 (4–14) | 12.20 | 2.9 |
| Stage 4 | 426,324 | 10 (4–19) | 15.35 | 7 (3–14) | 11.44 | 3.3 |
| All | 2,035,092 | 6 (3–12) | 10.04 | 5 (2–9) | 7.36 | 4.8 |

Counted encounter types: Office Visit; Hospital Encounter; Telemedicine; Telemedicine Visit-Phone; Procedure Visit; Clinical Support; PANES VISIT; Prenatal visit; Postpartum; Lab Draw; REI Lab; LPCH Vitals; Surgery; Ancillary Procedure; Immunization; Immunotherapy; Intake; Physical Therapy; Occupational Therapy; Speech Therapy; Nutrition; Cardiac Rehab; Pulmonary Rehab; Audiology Visit; Device Check Visit; Sleep Study; Cardiopulmonary; AMB Care Pharmacist Visit; Pharmacy Visit; Anticoagulation Monitoring; Anti-coag visit; Anti Coag SHC; Lipid Monitoring; Non-Epic Clinic Visit; Offsite Visit (SNF, Dialysis, Outside Hospital); Offsite Visit (Home Visit, Board & Care); Off Site Visit; Patient Off Site Visit; Allied Health; Social Work; Education; Lactation Encounter; Concierge; Ophth Exam; Contact Lens Teaching; Hospital.

Supplementary Table 7: **Clinical contact by stage.** Panel patient-years, each at the patient's stage in that calendar year. A clinical contact is an encounter in which the patient was seen, in person, by video or as a scheduled telephone visit; the 46 counted encounter types are listed in the note to the table. Written and telephone communication (patient messages, telephone encounters, nurse triage, refill requests, e-visits) is excluded as part of the outcome itself, as are records without an encounter (appointment bookings, orders only, scans, letters, billing and external results). A measurement day is a calendar day with a recorded blood pressure or body-mass index or a laboratory result; encounters present in both exports count once. The 53 patient-years without any encounter or measurement count as zero.

*Reproductive themes among women.* Supplementary Table 8 gives the share and rate of the reproductive themes among women within age bands, and of thyroid needs among women and men.

| | | Share of clustered needs, % | | | | | Rate, needs per patient-year | | | | |
|---|---|---|---|---|---|---|---|---|---|---|---|
| Sex and age band | Patient-years, stage 0 / 4 | Stage 0 | 1 | 2 | 3 | 4 | Stage 0 | 1 | 2 | 3 | 4 |
| **Fertility** | | | | | | | | | | | |
| Women, under 40 | 113,650 / 10,776 | 4.03 | 4.96 | 2.98 | 1.56 | 1.63 | 0.1764 | 0.2330 | 0.2022 | 0.1603 | 0.1578 |
| Women, 40s | 47,840 / 14,150 | 1.46 | 1.67 | 0.98 | 0.45 | 0.53 | 0.0698 | 0.0779 | 0.0692 | 0.0469 | 0.0542 |
| Women, 50s | 39,373 / 26,468 | 0.43 | 0.41 | 0.32 | 0.17 | 0.21 | 0.0211 | 0.0195 | 0.0217 | 0.0186 | 0.0210 |
| Women, 60s | 26,153 / 45,398 | 0.25 | 0.29 | 0.23 | 0.13 | 0.16 | 0.0123 | 0.0145 | 0.0155 | 0.0122 | 0.0158 |
| Women, 70 and over | 14,068 / 98,036 | 0.18 | 0.23 | 0.19 | 0.19 | 0.13 | 0.0084 | 0.0111 | 0.0114 | 0.0151 | 0.0113 |
| **Contraception** | | | | | | | | | | | |
| Women, under 40 | 113,650 / 10,776 | 2.99 | 2.15 | 1.84 | 0.49 | 0.48 | 0.1308 | 0.1012 | 0.1249 | 0.0503 | 0.0468 |
| Women, 40s | 47,840 / 14,150 | 0.98 | 0.92 | 0.68 | 0.24 | 0.24 | 0.0470 | 0.0428 | 0.0486 | 0.0252 | 0.0242 |
| Women, 50s | 39,373 / 26,468 | 0.22 | 0.20 | 0.16 | 0.04 | 0.07 | 0.0109 | 0.0095 | 0.0108 | 0.0047 | 0.0066 |
| Women, 60s | 26,153 / 45,398 | 0.01 | 0.01 | 0.01 | 0.01 | 0.01 | 0.0005 | 0.0007 | 0.0004 | 0.0009 | 0.0009 |
| Women, 70 and over | 14,068 / 98,036 | 0.01 | 0.01 | 0.00 | 0.01 | 0.01 | 0.0004 | 0.0004 | 0.0003 | 0.0007 | 0.0005 |
| **Mammography** | | | | | | | | | | | |
| Women, under 40 | 113,650 / 10,776 | 0.49 | 0.39 | 0.30 | 0.17 | 0.21 | 0.0214 | 0.0185 | 0.0204 | 0.0176 | 0.0200 |
| Women, 40s | 47,840 / 14,150 | 3.32 | 2.94 | 1.86 | 1.08 | 0.92 | 0.1585 | 0.1367 | 0.1318 | 0.1140 | 0.0944 |
| Women, 50s | 39,373 / 26,468 | 3.04 | 3.06 | 2.09 | 0.79 | 1.07 | 0.1474 | 0.1460 | 0.1436 | 0.0848 | 0.1047 |
| Women, 60s | 26,153 / 45,398 | 2.38 | 2.71 | 2.04 | 0.86 | 1.09 | 0.1169 | 0.1360 | 0.1375 | 0.0833 | 0.1090 |
| Women, 70 and over | 14,068 / 98,036 | 1.48 | 2.01 | 1.64 | 1.41 | 0.95 | 0.0704 | 0.0972 | 0.1011 | 0.1111 | 0.0825 |
| **Hormones and menopause** | | | | | | | | | | | |
| Women, under 40 | 113,650 / 10,776 | 0.62 | 0.57 | 0.59 | 0.45 | 0.30 | 0.0272 | 0.0267 | 0.0402 | 0.0463 | 0.0291 |
| Women, 40s | 47,840 / 14,150 | 1.55 | 1.36 | 1.11 | 0.52 | 0.76 | 0.0742 | 0.0634 | 0.0784 | 0.0548 | 0.0780 |
| Women, 50s | 39,373 / 26,468 | 3.20 | 2.61 | 1.62 | 0.73 | 1.00 | 0.1550 | 0.1244 | 0.1108 | 0.0786 | 0.0976 |
| Women, 60s | 26,153 / 45,398 | 1.42 | 1.12 | 0.75 | 0.32 | 0.46 | 0.0698 | 0.0562 | 0.0505 | 0.0311 | 0.0455 |
| Women, 70 and over | 14,068 / 98,036 | 0.77 | 0.77 | 0.54 | 0.37 | 0.34 | 0.0366 | 0.0369 | 0.0331 | 0.0290 | 0.0299 |
| **Thyroid** | | | | | | | | | | | |
| Women, under 40 | 113,650 / 10,776 | 2.24 | 2.51 | 1.99 | 1.21 | 1.23 | 0.0982 | 0.1181 | 0.1348 | 0.1245 | 0.1185 |
| Women, 40s | 47,840 / 14,150 | 2.62 | 3.00 | 2.04 | 1.15 | 1.37 | 0.1251 | 0.1395 | 0.1443 | 0.1211 | 0.1399 |
| Women, 50s | 39,373 / 26,468 | 2.29 | 2.55 | 1.98 | 1.38 | 1.50 | 0.1110 | 0.1216 | 0.1361 | 0.1481 | 0.1462 |
| Women, 60s | 26,153 / 45,398 | 2.10 | 2.38 | 1.93 | 1.26 | 1.38 | 0.1028 | 0.1192 | 0.1300 | 0.1215 | 0.1373 |
| Women, 70 and over | 14,068 / 98,036 | 1.65 | 2.07 | 1.69 | 1.53 | 1.39 | 0.0788 | 0.0998 | 0.1043 | 0.1212 | 0.1206 |
| Men, under 40 | 43,841 / 9,950 | 0.60 | 0.79 | 0.80 | 0.38 | 0.61 | 0.0224 | 0.0285 | 0.0414 | 0.0296 | 0.0438 |
| Men, 40s | 14,082 / 14,898 | 0.82 | 0.97 | 0.99 | 0.60 | 0.57 | 0.0311 | 0.0357 | 0.0508 | 0.0464 | 0.0388 |
| Men, 50s | 10,929 / 33,700 | 0.99 | 1.00 | 0.89 | 0.81 | 0.70 | 0.0380 | 0.0366 | 0.0456 | 0.0598 | 0.0489 |
| Men, 60s | 8,493 / 62,088 | 0.78 | 0.90 | 0.89 | 0.78 | 0.65 | 0.0314 | 0.0357 | 0.0487 | 0.0556 | 0.0482 |
| Men, 70 and over | 5,807 / 110,016 | 0.50 | 0.71 | 0.75 | 0.76 | 0.68 | 0.0201 | 0.0288 | 0.0401 | 0.0496 | 0.0504 |

Supplementary Table 8: **Reproductive themes among women, and thyroid needs, within age bands.** Panel patient-years with recorded sex and age, by age in the year. Share is the theme's needs among all clustered needs of the same sex, age band and stage; rate is the theme's needs per panel patient-year. Every cell rests on at least 1,000 patient-years.

### Supplementary Note 5: Reporting checklists

Supplementary Tables 9 and 10 map each item of the RECORD checklist for routinely collected health data and of the TRIPOD-LLM checklist to the section of the main text or of this Supplement that addresses it. TRIPOD-LLM is read for a study that applies an existing large language model (LLM) to an information-extraction task; items that apply only to LLM development or to other tasks are marked not applicable.

| Item | Checklist item | Location |
| --- | --- | --- |
| 1(a) | Indicate the study's design with a commonly used term in the title or the abstract | Methods, Study population and data source |
| 1(b) | Provide in the abstract an informative and balanced summary of what was done and what was found | Abstract |
| RECORD 1.1 | The type of data used should be specified in the title or abstract. When possible, the name of the databases used should be included. | Abstract; Methods, Study population and data source |
| RECORD 1.2 | If applicable, the geographic region and timeframe within which the study took place should be reported in the title or abstract. | Abstract |
| RECORD 1.3 | If linkage between databases was conducted for the study, this should be clearly stated in the title or abstract. | Methods, Study population and data source |
| 2 | Explain the scientific background and rationale for the investigation being reported | Introduction |
| 3 | State specific objectives, including any prespecified hypotheses | Introduction, last paragraph |
| 4 | Present key elements of study design early in the paper | Introduction; Methods, Study population and data source |
| 5 | Describe the setting, locations, and relevant dates, including periods of recruitment, exposure, follow-up, and data collection | Methods, Study population and data source |
| 6(a) | Cohort study - Give the eligibility criteria, and the sources and methods of selection of participants. Describe methods of follow-up / Case-control study - Give the eligibility criteria, and the sources and methods of case ascertainment and control selection. Give the rationale for the choice of cases and controls / Cross-sectional study - Give the eligibility criteria, and the sources and methods of selection of participants | Methods, Study population and data source; Fig. 5 |
| 6(b) | Cohort study - For matched studies, give matching criteria and number of exposed and unexposed / Case-control study - For matched studies, give matching criteria and the number of controls per case | Not applicable (no matched analysis) |
| RECORD 6.1 | The methods of study population selection (such as codes or algorithms used to identify subjects) should be listed in detail. If this is not possible, an explanation should be provided. | Methods, Study population and data source; Table 1 (legend); Code availability |
| RECORD 6.2 | Any validation studies of the codes or algorithms used to select the population should be referenced. If validation was conducted for this study and not published elsewhere, detailed methods and results should be provided. | Methods, ANCHOR, Operationalizing the 2026 guideline (calcium extractor; PREVENT reference check); Supplementary Note 6 |
| RECORD 6.3 | If the study involved linkage of databases, consider use of a flow diagram or other graphical display to demonstrate the data linkage process, including the number of individuals with linked data at each stage. | Fig. 5 |
| 7 | Clearly define all outcomes, exposures, predictors, potential confounders, and effect modifiers. Give diagnostic criteria, if applicable. | Methods, HEARD, The extraction layer; Methods, ANCHOR; Supplementary Note 6; Table 1; Methods, Statistics and reproducibility |
| RECORD 7.1 | A complete list of codes and algorithms used to classify exposures, outcomes, confounders, and effect modifiers should be provided. If these cannot be reported, an explanation should be provided. | Methods, ANCHOR, Operationalizing the 2026 guideline; Table 1 (legend); Supplementary Note 6; Code availability |
| 8 | For each variable of interest, give sources of data and details of methods of assessment (measurement). Describe comparability of assessment methods if there is more than one group | Methods, Study population and data source; Methods, ANCHOR; Supplementary Note 6; Methods, HEARD |
| 9 | Describe any efforts to address potential sources of bias | Methods, Statistics and reproducibility, Cross-sectional composition (standardizations); Methods, HEARD, Validation of the extraction |
| 10 | Explain how the study size was arrived at | Methods, Study population and data source |

*Continued on the next page*

| Item | Checklist item | Location |
| --- | --- | --- |
| 11 | Explain how quantitative variables were handled in the analyses. If applicable, describe which groupings were chosen, and why | Methods, Statistics and reproducibility; Supplementary Table 6 (legend) |
| 12(a) | Describe all statistical methods, including those used to control for confounding | Methods, Statistics and reproducibility |
| 12(b) | Describe any methods used to examine subgroups and interactions | Methods, Statistics and reproducibility, Cross-sectional composition |
| 12(c) | Explain how missing data were addressed | Methods, ANCHOR, Operationalizing the 2026 guideline; Methods, ANCHOR, Annual anchoring (patient-years without a stage); Supplementary Table 1 (legend); Supplementary Note 6 |
| 12(d) | Cohort study - If applicable, explain how loss to follow-up was addressed / Case-control study - If applicable, explain how matching of cases and controls was addressed / Cross-sectional study - If applicable, describe analytical methods taking account of sampling strategy | Methods, ANCHOR, Annual anchoring; Methods, Statistics and reproducibility, Cross-sectional composition (rates per patient-year of observation) |
| 12(e) | Describe any sensitivity analyses | Methods, Statistics and reproducibility, Cross-sectional composition; Supplementary Note 4 |
| RECORD 12.1 | Authors should describe the extent to which the investigators had access to the database population used to create the study population. | Methods, Study population and data source |
| RECORD 12.2 | Authors should provide information on the data cleaning methods used in the study. | Methods, HEARD, From raw messages to episodes; Methods, ANCHOR, Operationalizing the 2026 guideline |
| RECORD 12.3 | State whether the study included person-level, institutional-level, or other data linkage across two or more databases. The methods of linkage and methods of linkage quality evaluation should be provided. | Methods, Study population and data source |
| 13(a) | Report the numbers of individuals at each stage of the study (e.g., numbers potentially eligible, examined for eligibility, confirmed eligible, included in the study, completing follow-up, and analysed) | Methods, Study population and data source; Fig. 5 |
| 13(b) | Give reasons for non-participation at each stage. | Fig. 5 (boxes on the right) |
| 13(c) | Consider use of a flow diagram | Fig. 5 |
| RECORD 13.1 | Describe in detail the selection of the persons included in the study (i.e., study population selection) including filtering based on data quality, data availability and linkage. The selection of included persons can be described in the text and/or by means of the study flow diagram. | Methods, Study population and data source; Fig. 5 |
| 14(a) | Give characteristics of study participants (e.g., demographic, clinical, social) and information on exposures and potential confounders | Methods, Study population and data source; Supplementary Note 1; Supplementary Table 1; Supplementary Table 7 |
| 14(b) | Indicate the number of participants with missing data for each variable of interest | Supplementary Table 1 (legend); Supplementary Note 1; Methods, ANCHOR, Annual anchoring |
| 14(c) | Cohort study - summarise follow-up time (e.g., average and total amount) | Supplementary Note 1 |
| 15 | Cohort study - Report numbers of outcome events or summary measures over time / Case-control study - Report numbers in each exposure category, or summary measures of exposure / Cross-sectional study - Report numbers of outcome events or summary measures | Supplementary Note 1; Results, Extracting patient needs at scale; Results, The needs of CKM patients |
| 16(a) | Give unadjusted estimates and, if applicable, confounder-adjusted estimates and their precision (e.g., 95% confidence interval). Make clear which confounders were adjusted for and why they were included | Results, Each CKM stage has its own need profile (crude rates per patient-year and shares by stage; value standardized for age and sex; split-half floor); Results, The needs of CKM patients (share of core CKM themes with 95% CI); Supplementary Table 6 (values standardized for age and sex, clinical contacts per patient-year and calendar year); Methods, Statistics and reproducibility, Reporting approach (intervals) |
| 16(b) | Report category boundaries when continuous variables were categorized | Supplementary Table 6 (legend) |

*Continued on the next page*

| Item | Checklist item | Location |
| --- | --- | --- |
| 16(c) | If relevant, consider translating estimates of relative risk into absolute risk for a meaningful time period | Results, Each CKM stage has its own need profile (fold changes reported beside absolute rates per patient-year) |
| 17 | Report other analyses done—e.g., analyses of subgroups and interactions, and sensitivity analyses | Results; Supplementary Note 4 |
| 18 | Summarise key results with reference to study objectives | Discussion, first paragraph |
| 19 | Discuss limitations of the study, taking into account sources of potential bias or imprecision. Discuss both direction and magnitude of any potential bias | Discussion, limitations paragraph |
| RECORD 19.1 | Discuss the implications of using data that were not created or collected to answer the specific research question(s). Include discussion of misclassification bias, unmeasured confounding, missing data, and changing eligibility over time, as they pertain to the study being reported. | Discussion, limitations paragraph |
| 20 | Give a cautious overall interpretation of results considering objectives, limitations, multiplicity of analyses, results from similar studies, and other relevant evidence | Discussion |
| 21 | Discuss the generalisability (external validity) of the study results | Discussion, limitations paragraph |
| 22 | Give the source of funding and the role of the funders for the present study and, if applicable, for the original study on which the present article is based | Acknowledgments (funding statement) |
| RECORD 22.1 | Authors should provide information on how to access any supplemental information such as the study protocol, raw data, or programming code. | Data availability; Code availability; Methods, Study population and data source |

Supplementary Table 9: **RECORD checklist.** STROBE items with the RECORD extensions, and where each is addressed. Item text as in the published checklist.

*Continued on the next page*

| Item | Section | Checklist item | Location |
|---|---|---|---|


| Item | Section | Checklist item | Location |
|---|---|---|---|
| 1 | Title | Identify the study as developing, fine-tuning, and/or evaluating the performance of an LLM, specifying the task, the target population, and the outcome to be predicted. | Abstract |
| 2 | Abstract | See TRIPOD-LLM for Abstracts | Abstract (items 2a to 2l) |
| 2a | Abstract: Title | Identify the study as developing, fine-tuning and/or evaluating the performance of an LLM, specifying the task, the target population and the outcome to be predicted. | Abstract; Methods, HEARD, The extraction layer |
| 2b | Abstract: Background | Provide a brief explanation of the healthcare context, use case and rationale for developing or evaluating the performance of an LLM. | Abstract; Introduction |
| 2c | Abstract: Objectives | Specify the study objectives, including whether the study describes LLMs development, tuning and/ or evaluation | Abstract; Methods, HEARD, The extraction layer |
| 2d | Abstract | Describe the key elements of the study setting. | Abstract |
| 2e | Abstract | Detail all data used in the study, specify data splits and any selective use of data. | Abstract; Methods, HEARD, Validation of the extraction |
| 2f | Abstract | Specify the name and version of LLM(s) used. | Methods, HEARD, The extraction layer |
| 2g | Abstract: Methods | Briefly summarize the LLM-building steps, including any fine-tuning, reward modeling and RLHF. | Not applicable |
| 2h | Abstract: Methods | Describe the specific tasks performed by the LLMs (for example, medical QA, summarization and extraction), highlighting key inputs and outputs used in the final LLM. | Abstract |
| 2i | Abstract: Methods | Specify the evaluation datasets/populations used, including the endpoint evaluated, and detail whether this information was held out during training/tuning where relevant and what measure(s) were used to evaluate LLM performance. | Abstract (validation by physicians named); Methods, HEARD, Validation of the extraction (sample and measures) |
| 2j | Abstract: Results | Give an overall report and interpretation of the main results. | Abstract |
| 2k | Abstract: Discussion | Explicitly state any broader implications or concerns that have arisen in light of these results. | Abstract |
| 2l | Abstract: Other | Give the registration number and name of the registry or repository (if relevant). | Not applicable |
| 3a | Background | Explain the healthcare context / use case (e.g., administrative, diagnostic, therapeutic, clinical workflow) and rationale for developing or evaluating the LLM, including references to existing approaches and models. | Introduction; Methods, HEARD, The extraction layer |
| 3b | Background | Describe the target population and the intended use of the LLM in the context of the care pathway, including its intended users in current gold standard practices (e.g., healthcare professionals, patients, public, or administrators). | Discussion, limitations paragraph; Methods, Analysis pipeline |
| 4 | Objectives | Specify the study objectives, including whether the study describes the initial development, fine-tuning, or validation of an LLM (or multiple stages). | Introduction, last paragraph; Methods, HEARD, The extraction layer |
| 5a | Data | Describe the sources of data separately for the training, tuning, and/or evaluation datasets and the rationale for using these data (e.g., web corpora, clinical research/trial data, EHR data, or unknown). | Methods, HEARD, Validation of the extraction; The extraction layer (model paper cited for training data) |
| 5b | Data | Describe the relevant data points and provide a quantitative and qualitative description of their distribution and other relevant descriptors of the dataset (e.g., source, languages, countries of origin) | Methods, HEARD, From raw messages to episodes; Supplementary Table 1 |
| 5c | Data | Specifically state the date of the oldest and newest item of text used in the development process (training, fine-tuning, reward modeling) and in the evaluation datasets. | Methods, HEARD, The extraction layer; Validation of the extraction |
| 5d | Data | Describe any data pre-processing and quality checking, including whether this was similar across text corpora, institutions, and relevant socio-demographic groups. | Methods, HEARD, From raw messages to episodes; Methods, Study population and data source |
| 5e | Data | Describe how missing and imbalanced data were handled and provide reasons for omitting any data. | Methods, HEARD, The extraction layer; Methods, ANCHOR, Annual anchoring (episodes in patient-years without a stage) |

*Continued on the next page*

| Item | Section | Checklist item | Location |
| --- | --- | --- | --- |
| 6a | Analytical Methods | Report the LLM name, version, and last date of training. | Methods, HEARD, The extraction layer |
| 6b | Analytical Methods | Report details of LLM development process, such as LLM architecture, training, fine-tuning procedures, and alignment strategy (e.g., reinforcement learning, direct preference optimization, etc.) and alignment goals (e.g., helpfulness, honesty, harmlessness, etc.). | Not applicable |
| 6c | Analytical Methods | Report details of how text was generated using the LLM, including any prompt engineering (including consistency of outputs), and inference settings (e.g., seed, temperature, max token length, penalties), as relevant. | Methods, HEARD, The extraction layer; Supplementary Data 1 |
| 6d | Analytical Methods | Specify the initial and post-processed output of the LLM (e.g., probabilities, classification, unstructured text). | Methods, HEARD, The extraction layer; Supplementary Note 2 |
| 6e | Analytical Methods | Provide details and rationale for any classification and, if applicable, how the probabilities were determined and thresholds identified. | Methods, HEARD, The extraction layer (need type, answer status) |
| 7a | LLM Output | Include metrics that capture the quality of generative outputs, such as consistency, relevance, and accuracy, compared to gold standards. | Not applicable |
| 7b | LLM Output | Report the outcome metrics’ relevance to downstream task at deployment time and, where applicable, correlation of metric to human evaluation of the text for the intended use. | Discussion, limitations paragraph (residual extraction error) |
| 7c | LLM Output | Clearly define the outcome, how the LLM predictions were calculated (e.g., formula, code, object, API), the date of inference for closed-source LLMs, and evaluation metrics. | Methods, HEARD, The extraction layer; Validation of the extraction |
| 7d | LLM Output | If outcome assessment requires subjective interpretation, describe the qualifications of the assessors, any instructions provided, relevant information on demographics of the assessors, and inter-assessor agreement. | Methods, HEARD, Validation of the extraction; Supplementary Table 3; Supplementary Note 2 |
| 7e | LLM Output | Specify how performance was compared to other LLMs, humans, and other benchmarks or standards. | Methods, HEARD, The extraction layer (model selection); Validation of the extraction (two physicians) |
| 8a | Annotation | If annotation was done, report how text was labeled, including providing specific annotation guidelines with examples. | Supplementary Note 2, Supplementary Table 2 |
| 8b | Annotation | If annotation was done, report how many annotators labeled the dataset(s), including the proportion of data in each dataset that were annotated by more than 1 annotator, and the inter-annotator agreement. | Methods, HEARD, Validation of the extraction; Results, Extracting patient needs at scale; Supplementary Table 3; Supplementary Note 2 |
| 8c | Annotation | If annotation was done, provide information on the background and experience of the annotators or characteristics of any models involved in labelling. | Methods, HEARD, Validation of the extraction |
| 9a | Prompting | If research involved prompting LLMs, provide details on the processes used during prompt design, curation, and selection. | Methods, HEARD, The extraction layer; Supplementary Note 2; Supplementary Data 1 |
| 9b | Prompting | If research involved prompting LLMs, report what data were used to develop the prompts. | Methods, HEARD, The extraction layer |
| 10 | Summarization | Describe any preprocessing of the data before summarization. | Not applicable |
| 11 | Instruction tuning/Alignment | If instruction tuning/alignment strategies were used, what were the instructions, data, and interface used for evaluation, and what were the characteristics of the populations doing evaluation? | Not applicable |
| 12 | Compute | Report compute, or proxies thereof (e.g., time on what and how many machines, cost on what and how many machines, inference time, floating-point operations per second (FLOPs)), required to carry out methods. | Methods, HEARD, The extraction layer |
| 13 | Ethical Approval | Name the institutional research board or ethics committee that approved the study and describe the participant-informed consent or the ethics committee waiver of informed consent. | Methods, Study population and data source |
| 14a | Open Science | Give the source of funding and the role of the funders for the present study. | Acknowledgments (funding statement) |

*Continued on the next page*

| Item | Section | Checklist item | Location |
| --- | --- | --- | --- |
| 14b | Open Science | Declare any conflicts of interest and financial disclosures for all authors. | Competing interests |
| 14c | Open Science | Indicate where the study protocol can be accessed or state that a protocol was not prepared. | Methods, Study population and data source (no separate study protocol was prepared) |
| 14d | Open Science | Provide registration information for the study, including register name and registration number, or state that the study was not registered. | Methods, Study population and data source (the study was not prospectively registered) |
| 14e | Open Science | Provide details of the availability of the study data. | Data availability |
| 14f | Open Science | Provide details of the availability of the code to reproduce the study results. | Code availability |
| 15 | Public Involvement | Provide details of any patient and public involvement during the design, conduct, reporting, interpretation, or dissemination of the study or state no involvement. | Patient and public involvement (no involvement) |
| 16a | Participants | When using patient/EHR data, describe the flow of text/EHR/patient data through the study, including the number of documents/questions/participants with and without the outcome/label and follow-up time as applicable. | Methods, HEARD, The extraction layer; Fig. 5 |
| 16b | Participants | When using patient/EHR data, report the characteristics overall and, for each data source or setting, and for development/evaluation splits, including the key dates, key characteristics, and sample size. | Supplementary Note 1; Supplementary Table 1; Methods, HEARD, Validation of the extraction |
| 16c | Participants | For LLM evaluation that include clinical outcomes, show a comparison of the distribution of important clinical variables that may be associated with the outcome between development and evaluation data, if available. | Not applicable |
| 16d | Participants | When using patient/EHR data, specify the number of participants and outcome events in each analysis (e.g., for LLM development, hyperparameter tuning, LLM evaluation). | Methods, HEARD, Validation of the extraction; Results, Extracting patient needs at scale; Fig. 5 |
| 17 | Performance | Report LLM performance according to pre-specified metrics (see item 7a) and/or human evaluation (see item 7d). | Results, Extracting patient needs at scale; Supplementary Table 3; Methods, Statistics and reproducibility, Reporting approach (intervals) |
| 18 | LLM Updating | If applicable, report the results from any LLM updating, including the updated LLM and subsequent performance. | Not applicable |
| 19a | Interpretation | Give an overall interpretation of the main results, including issues of fairness in the context of the objectives and previous studies. | Discussion |
| 19b | Limitations | Discuss any limitations of the study and their effects on any biases, statistical uncertainty, and generalizability. | Discussion, limitations paragraph |
| 19c | Usability of the LLM in context | Describe any known challenges in using data for the specified task and domain context with reference to representation, missingness, harmonization, and bias. | Discussion, limitations paragraph |
| 19d | Usability of the LLM in context | Define the intended use for the implementation under evaluation, including the intended input, end-user, level of autonomy/human oversight. | Discussion, limitations paragraph |
| 19e | Usability of the LLM in context | If applicable, describe how poor quality or unavailable input data should be assessed and handled when implementing the LLM, i.e., what is the usability of the LLM in the context of current clinical care. | Not applicable |
| 19f | Usability of the LLM in context | If applicable, specify whether users will be required to interact in the handling of the input data or use of the LLM, and what level of expertise is required of users. | Not applicable |
| 19g | Usability of the LLM in context | Discuss any next steps for future research, with a specific view to applicability and generalizability of the LLM. | Discussion, fourth paragraph (possible use in tools that answer patient messages) |

Supplementary Table 10: **TRIPOD-LLM checklist.** Items and sub-items of the TRIPOD-LLM statement, and where each is addressed; the abstract sub-items 2a to 2l follow TRIPOD-LLM for Abstracts. Not applicable marks sub-items that concern LLM development or tasks other than information extraction.

### Supplementary Note 6: Stage assignment from coronary artery calcium, biomarkers and predicted risk

*Coronary artery calcium.* The extractor is a deterministic, prioritized regular-expression algorithm with a rule-in design, assigning a positive score only when the report states one. It was validated on 302 randomly drawn reports, stratified by extracted value, including reports that name a calcium score without a value, by year group and by template group, with high values oversampled so that sensitivity could be estimated with narrow confidence intervals, and the estimates were weighted back to the 87,317 source reports. Intervals are percentile intervals from 2,000 bootstrap replicates that resample the audited reports within the five sampling strata. In none of the 302 reports did the extractor mistakenly take a vessel-level subtotal, a volume score, or a value quoted from a prior study for the total, although all three appeared in the sample.

*Pre-heart-failure biomarkers.* B-type natriuretic peptide (BNP) was excluded because the N-terminal pro-B-type natriuretic peptide (NT-proBNP) threshold does not apply to it. For troponin, only high-sensitivity assays reported in ng/L were eligible, as a high-sensitivity cut-off applied to a standard assay is a units error, and where sex was unavailable, the higher of the sex-specific thresholds applied.

*Predicted cardiovascular risk.* At every run, the implementation of the Predicting Risk of cardiovascular disease EVENTs (PREVENT) equation for cardiovascular disease reproduced the published reference value before touching cohort data and aborted on mismatch. Continuous predictors outside the validated domains were set to the nearest bound (systolic blood pressure 90 to 180 mmHg, total cholesterol 130 to 320 mg/dL, high-density lipoprotein (HDL) cholesterol 20 to 100 mg/dL, estimated glomerular filtration rate (eGFR) 15 to 140 mL/min/1.73 $m^2$), and undocumented smoking was treated as non-smoking, per the published convention. Smoking status was the most recently recorded value for each patient, and a medication order counted only if its status at export was not canceled, discontinued or suspended.
